# Mortality levels, inequalities and probable causes of death in conflict-affected Tigray, Ethiopia: a retrospective household survey with linked verbal autopsy

**DOI:** 10.64898/2026.12.27.26371546

**Authors:** Haftu Gebrehiwot, Dawit Gebregziabher, Jennifer Palmer, Mohamedawel Mohamedniguss Ebrahim, Afeworki Mulugeta

## Abstract

**Background:** Following the November 2022 Pretoria Agreement, healthcare and livelihoods in Tigray remain disrupted. We examined mortality levels, inequalities and probable causes and circumstances of death from February 2025 to January 2026.

**Methods:** A retrospective cross-sectional household survey covered 18 purposively selected districts and three displacement sites. Rates used reconstructed person-time; cluster-robust Poisson regression assessed inequalities. InterVA-5 outputs provided probability-weighted cause fractions and circumstance classifications.

**Results:** Across 6,390 households and 27,955 roster members, 171 live-born deaths (18 under five) were eligible; three stillbirths were recorded. Crude and humanitarian U5MR were 0.167 (95% CI 0.137-0.203) and 0.128 (95% CI 0.069-0.237) per 10,000 corresponding person-days. Southern and North Western zones accounted for 66.7% of U5 deaths but 28.1% of under-five person-time. Bora had the highest observed district rates (0.370 and 0.662, respectively), although events were sparse. Male crude mortality was higher (incidence rate ratio (IRR) 1.68, 95% CI 1.23-2.28), retaining support after illustrative multiple-comparison adjustment. Rural versus urban under-five mortality (IRR 3.45, 95% CI 1.01-11.72) and age- and sex-adjusted adult displacement associations (IRR 1.33, 95% CI 0.84-2.10) remained uncertain. Among 167 linked eligible verbal autopsy outputs, prominent probability-weighted adult causes included other and unspecified cardiac diseases (10.8%), pulmonary tuberculosis (7.7%), HIV/AIDS-related conditions (7.6%), renal failure (6.2%) and severe malnutrition (4.7%). Meningitis and encephalitis (31.4%), HIV/AIDS-related conditions (12.3%) and diarrhoeal diseases (9.9%) were prominent among non-neonatal children and adolescents. Birth asphyxia accounted for 46.7% of cause probability among six neonatal outputs. Illness recognition, accessing care and perceived quality accounted for 53.3% of circumstance assignments.

**Conclusion:** CMR was descriptively higher than the 2019 pre-conflict estimate, although methodological differences limit direct comparison. Geographical and demographic mortality inequalities, alongside overlapping communicable, non-communicable and nutritional causes, highlight the need for differentiated humanitarian assistance, equitable restoration of essential healthcare services and strengthened mortality surveillance.

**Key messages:** *What is already known on this topic:* Wartime and early post-agreement studies in Tigray documented elevated mortality and substantial healthcare disruption, but integrated evidence on geographical and demographic mortality inequalities, probable causes and circumstances of death during later recovery periods remains limited.

*What this study adds:* CMR was descriptively higher than the 2019 pre-conflict estimate and remained stable across updated eligibility scenarios; Southern and North Western zones accounted for two-thirds of under-five deaths despite representing approximately 28% of under-five person-time. Higher male crude mortality was the most consistently supported demographic inequality, whereas rural childhood mortality and age- and sex-adjusted adult displacement associations remained uncertain. Linked verbal autopsy outputs highlighted overlapping communicable, non-communicable and nutritional causes, age-specific mortality patterns, including birth asphyxia among neonates, and potential challenges in illness recognition, accessing care and perceived quality of healthcare.

*How this study might affect research, practice or policy:* The findings support geographically differentiated humanitarian assessments, equitable restoration of essential healthcare services, particularly maternal, newborn, child and chronic disease care, and strengthened community-based mortality surveillance complemented by independent assessments of healthcare accessibility and unmet humanitarian needs.

## Introduction

Reliable mortality information underpins humanitarian needs assessment, prioritisation and recovery monitoring. Displacement, inaccessible populations, disrupted healthcare and incomplete civil registration and vital statistics (CRVS) complicate mortality ascertainment and estimation of populations at risk.^1,2,3,4^ Community-based mortality surveys combined with verbal autopsy (VA) can complement facility reporting where medical certification is incomplete.^4,5^

The armed conflict in Tigray, northern Ethiopia, which began in November 2020, disrupted healthcare, livelihoods and essential services.^6^ The African Union announcement of the 2 November 2022 Pretoria Agreement identified cessation of hostilities and restoration of services as priorities.^7^ Evidence of starvation-related mortality, displacement and uneven health-system recovery illustrates persistent vulnerabilities.^8,9,10^ We use systemic non-recovery as an interpretive framework describing interconnected deficits in healthcare, livelihoods and institutional capacities, including mortality information systems, that may coexist with adaptation and partial restoration. It is not a directly measured causal exposure.

Pre-conflict estimates indicate substantial declines in all-age mortality in Tigray between 1990 and 2019.^11^ Wartime investigations examined neonatal, under-five and adult mortality, while an early post-agreement study documented starvation-related deaths.^9,12,13,14^ These studies differ in population coverage, reference period, ascertainment and mortality indicators. Integrated evidence on mortality levels, inequalities, probable causes and surrounding circumstances during later periods of recovery remains limited.

We investigated mortality from February 2025 to January 2026 in selected rural, urban and displaced communities. We aimed to estimate mortality levels, examine geographical, sex, residence and displacement inequalities, and describe probable causes and circumstances of death to inform differentiated humanitarian assistance and equitable health-system recovery.

## Methods

### Study design and setting

A community-based retrospective cross-sectional household mortality survey with VA covered 1 February 2025 to 31 January 2026 (365 days). Recorded household questionnaire dates and electronic timestamps span 25 February to 10 March 2026. The study covered Central, Eastern, Mekelle, North Western, Southern and South Eastern zones (***Figure-1***). Direct data collection in Western Tigray was not possible because of access constraints; displacement sites at Mekelle, Selekhlekha and Shire hosting populations originating from Western Tigray were included. These displaced populations cannot represent residents remaining in inaccessible areas. The original questionnaire specified the recall window in the Ethiopian calendar (Yekatit 2017 to Yekatit 2018); the fixed Gregorian analytical period was adopted for the investigator-confirmed eligibility analysis.

**Figure-1:**
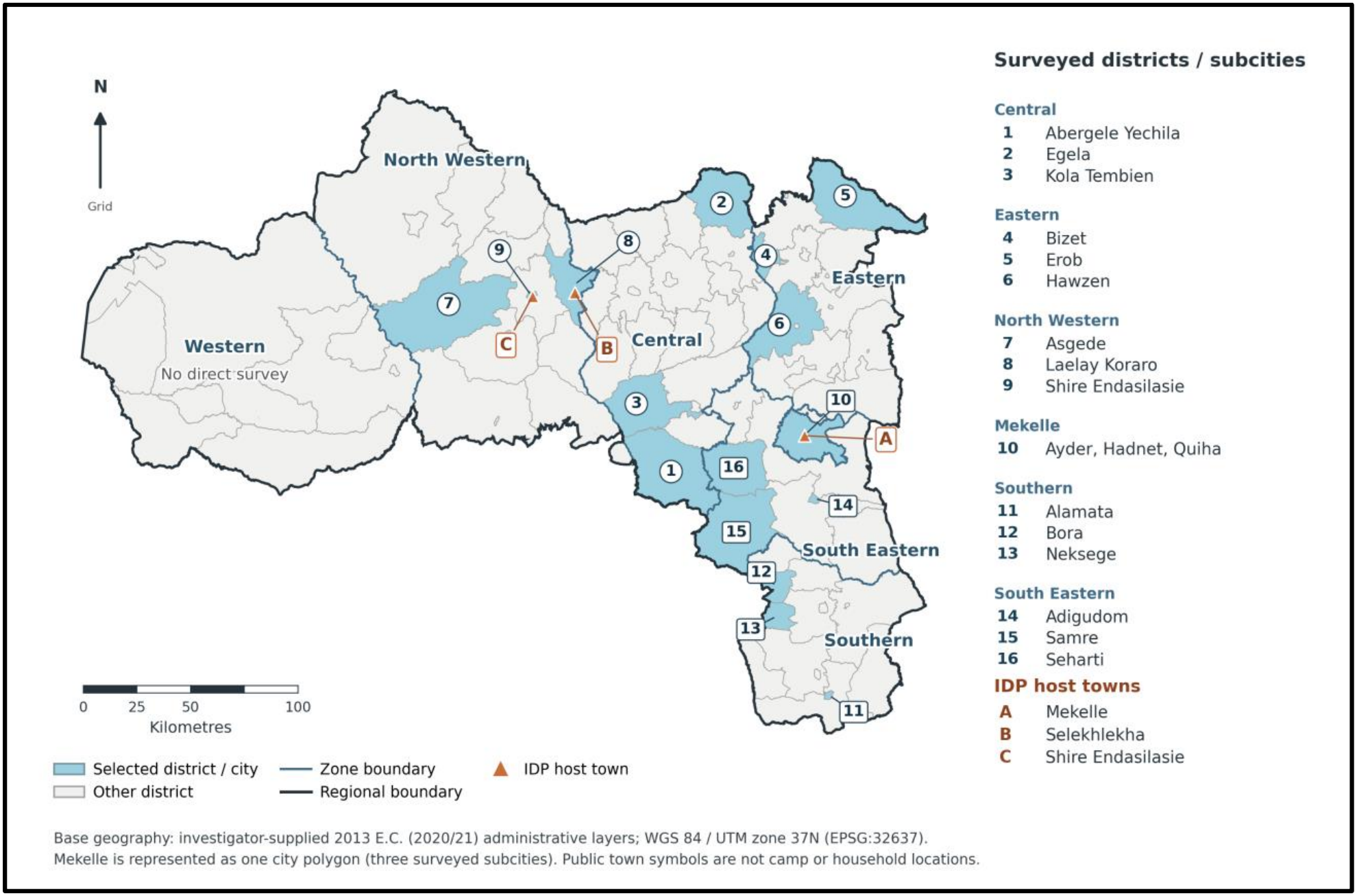
Geographical distribution of surveyed districts/subcities and displacement host towns in Tigray, Ethiopia. Shading denotes 16 mapped polygons corresponding to 18 surveyed districts/subcities; Ayder, Hadnet and Quiha are represented by the Mekelle city polygon. Triangles denote public host-town reference locations, not camp or household coordinates. Shading does not imply complete district coverage. Western Tigray was not directly sampled. Boundaries reflect investigator-supplied 2013 E.C. (2020/21) administrative geography and do not establish current territorial control.

**Figure-2.**
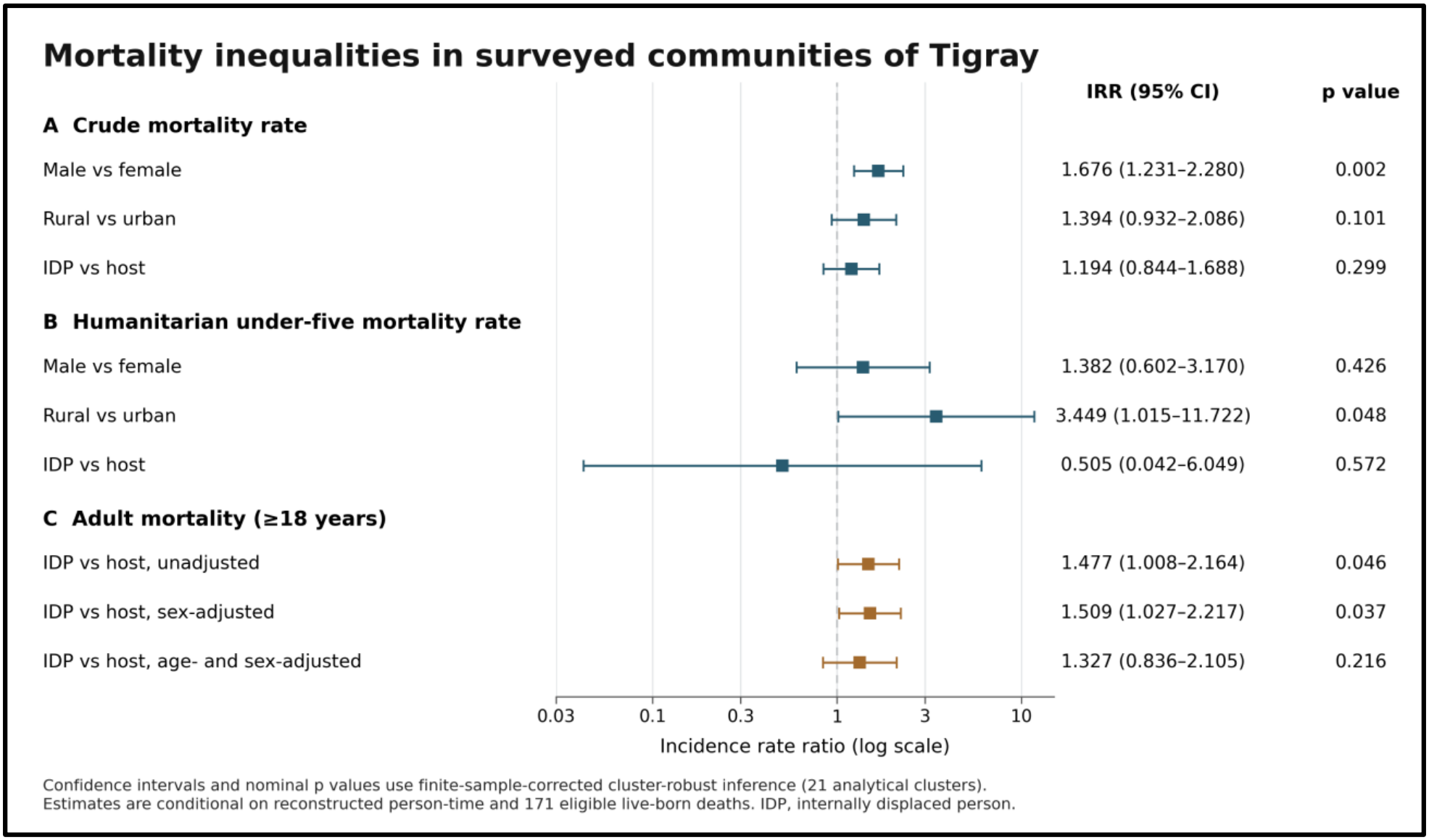
Incidence rate ratios and cluster-robust 95% CIs for CMR, humanitarian U5MR and adult mortality (≥18 years), February 2025 to January 2026. The dashed line indicates IRR=1. Adult displacement models compare IDPs with host-community adults using unadjusted, sex-adjusted and age- and sex-adjusted specifications. Inference conditions on reconstructed person-time and 21 analytical clusters.

### Study population and sample size

The study population comprised households and their members in selected communities. We determined the sample size using standard humanitarian mortality survey methods, with CMR as the primary outcome.^4,15^ Assuming an expected CMR of 0.28 deaths per 10,000 person-days, absolute precision of 0.05, a 95% confidence level, design effect of 2 and 365-day recall, a single-proportion approximation yielded a target of approximately 5,850 households after allowing for 5% non-response and a mean household size of 4.2. The same household sample was used for U5MR and other indicators; the study was not powered specifically for geographical or demographic subgroup comparisons (***online supplemental methods S1*.*7***).

### Sampling strategy

A multistage approach combined purposive district selection, reported random selection at intermediate stages and intended complete household enumeration. Eighteen districts (woredas) were purposively selected according to conflict impact, displacement burden, geographical coverage and operational accessibility. Within districts, administrative units (tabias or kebeles) and subsequently rural villages (kushets) or urban neighbourhoods (ketenas) were reportedly randomly selected. Three displacement sites were also included. The survey covered 21 locations (12 rural villages, six urban neighbourhoods and three displacement sites), where all eligible households were intended to be invited. The numbers approached, ineligible, refusing or not completing interviews were unavailable; a response rate could not be estimated. First-stage selection probabilities were unknown, so sampling weights were not applied; estimates describe the surveyed communities, not the entire region.

### Data collection and quality assurance

Trained fieldworkers from College of Health Sciences, Mekelle and Adigrat Universities used electronic household questionnaires on Android devices via KoboToolbox to record household composition, socioeconomic characteristics, residence, displacement, births and deaths. The study reported using the WHO 2022 VA instrument.^5^ Instruments were translated into Tigrigna and piloted, according to field documentation. Field supervision accompanied interviews. Post-collection checks documented discrepancies in identifiers, ages, dates, event eligibility and missing data. All 6,390 included household records documented consent; this is not the response rate. All 175 original death-related repeat-module records documented affirmative VA consent, as did the separate adult death form; consent scope was confirmed by investigators; survey-to-model linkage was verified separately.

### Population reconciliation and denominator construction

Household rosters and mortality records were reconciled using household and submission identifiers, member positions, reported household sizes and demographic information. Age units were standardised, with ambiguous values flagged. Seven roster members with unknown age contributed to all-age but not age-specific denominators. The reconstruction assumed 27,955 roster members survived to enumeration and assigned each 365 days (10,203,575 person-days); 30,238 eligible deceased-person days were added. Deceased persons aged at least one year contributed days from recall start to death, and infants from birth when within recall and available, or recall start otherwise. Implausible dates were not used and days were counted inclusively. After initial reconciliation, investigators re-examined 21 live-born death reports with missing or out-of-period original dates. They confirmed in-period eligibility for 19; for two of these, earlier working dates were retained as explicit person-time assumptions and alternatives assessed. Two reports with unresolved eligibility were excluded from the primary numerator and their added exposure removed, with inclusion assessed in sensitivity analyses (***online supplemental methods S1*.*1***). Investigators verified roster eligibility and approved the reconstructed denominator, including the 352-person-day correction. Individual entry and exit, births among survivors, migration and age transitions were incompletely captured. Age, sex, residence and displacement were treated as fixed. Estimates are conditional on these exposure and eligibility assumptions.

### Mortality indicators

CMR and humanitarian U5MR were defined as eligible live-born deaths overall and at ages under five, respectively, per 10,000 corresponding person-days.^4,15,16^ We use the term humanitarian U5MR to distinguish this rate from the probability of dying before age five per 1,000 live births reported by the Ethiopia Demographic and Health Survey (EDHS).^17^ These indicators have different denominators and are not directly comparable. Other age-specific rates used corresponding person-time; adult mortality was defined at age ≥18 years. Neonatal deaths occurred before 28 completed days, postneonatal deaths from 28 days to before the first birthday, and infant deaths before age one. Period neonatal, postneonatal and infant mortality ratios used deaths per 1,000 reported live births; stillbirths were reported separately per 1,000 reported total births. These birth-based ratios are provisional, not cohort probabilities, because they use reported births rather than complete birth cohorts and comprehensive demographic histories.

### Verbal autopsy and cause assignment

The field protocol reported the WHO 2022 instrument. Existing InterVA-5 outputs used WHO-2016-compatible indicators and low HIV and malaria prevalence settings.^5,18^ Investigators confirmed that all 175 original repeat-module records were exported in adult, child and neonatal order without within-module rearrangement. We linked survey events to raw and cleaned inputs by that order, corroborated by sex and selected symptom indicators, and joined outputs by model identifier. Reconciled survey ages, live-birth status and recall-period eligibility defined inclusion; stillbirths and the two unresolved death reports were excluded from primary live-born cause fractions. We summed assigned cause probabilities, retaining indeterminate probability, and summarised model-assigned Circumstances of Mortality Categories (COMCAT), including an exploratory combination of recognition, accessing care and perceived quality.^19^ The full local questionnaire-to-indicator mapping, preprocessing decisions and original model software version were not recovered; selected checks identified residual coding discrepancies. Cause and circumstance assignments remain probabilistic or algorithm-derived estimates, not clinically certified diagnoses or measures of preventability (***online supplemental methods S1*.*4– S1*.*5***).

### Statistical analysis

Household and individual characteristics were summarised using frequencies, percentages, means and standard deviations. Mortality rates used reconstructed exposure, with exact Poisson and, where applicable, cluster-aware 95% CIs.^20^ Poisson regression with a logarithmic person-time offset examined subgroup inequalities.^21^ The model was specified as:

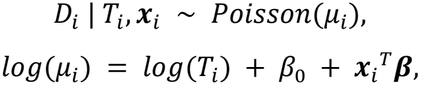

Here D_i_ is the eligible death count in stratum i, μ_i_ its expected count, T_i_ the reconstructed person-time, β_0_ the intercept, x_i_ the explanatory variables and β the coefficients. IRRs were calculated as exp(β_j_) with 95% CIs and two-sided p values. Models used household-by-sex cells or household-by-age-and-sex cells for adjusted adult analyses, excluding zero-exposure cells. The 21 analytical clusters were reconstructed from geographical and sampling identifiers and confirmed by investigators to correspond to the original sampling units. Finite-sample-corrected cluster-robust covariance and a t reference distribution with 20 degrees of freedom were used.^22,23^ Female sex, urban residence and host-community membership were reference groups. Adult displacement comparisons adjusted for sex and age (18–49, 50–64, ≥65 years), given their strong relation to mortality and potential differences in composition; residence was additionally included as a sensitivity adjustment, not a causal model.

Sensitivity analyses varied deceased-person exposure, birth and migration scenarios, under-five classifications, event-date eligibility (original-date restriction, alternative dates and inclusion of unresolved events) and neonatal eligibility, tested duplicate roster removal, cluster exclusions, conditional exact Poisson inference and Bonferroni and Holm corrections for six CMR/U5MR comparisons. VA analyses examined missing inputs and outputs, indeterminate probabilities and hypothetical exclusion of two confirmed live-born neonatal deaths without affirmative original signs of life. Scenario ranges are not CIs. R and Python were used; Python 3.12.16 (NumPy 2.3.5, pandas 2.2.3, SciPy 1.17.0) independently reproduced the frozen-data mortality models (***online supplemental methods S1*.*3–S1*.*7***).

### Patient and public involvement

Community involvement was reported and the research team confirmed the patient and public involvement declaration. The specific roles in study design, analysis and dissemination are not detailed in the available documentation.

## Results

### Study population and mortality events

The survey included 6,390 households (5,635 host and 755 internally displaced) and 27,955 reconciled roster members, of whom 14,350 (51.3%) were female, 16,644 (59.5%) rural, 3,648 (13.0%) internally displaced, 3,859 (13.8%) aged under five and 14,622 (52.3%) aged ≥18 years. Mean reported household size was 4.37 (SD 2.10). Unemployment was reported by 65.2% of displaced and 10.0% of host respondents. Among households with known head sex, female headship was 56.4% and 30.3%, respectively (***Table-1***); head sex was missing in 501 households (7.8%). Education frequencies were reconciled against the household exports (***online supplemental table S2***).

**Table-1:** Household and population characteristics in surveyed communities of Tigray, Ethiopia.

| **Characteristic** | **Overall** | **Host** | **IDP** |
|---|---|---|---|
| Households | 6,390 | 5,635 | 755 |
| Rural households | 3,751 (58.7) | 3,442 (61.1) | 309 (40.9) |
| Urban households | 2,639 (41.3) | 2,193 (38.9) | 446 (59.1) |
| Reported household size, mean (SD) | 4.37 (2.10) | 4.31 (2.09) | 4.83 (2.12) |
| Roster members | 27,955 | 24,307 | 3,648 |
| Female | 14,350 (51.3) | 12,455 (51.2) | 1,895 (51.9) |
| Male | 13,605 (48.7) | 11,852 (48.8) | 1,753 (48.1) |
| Under five years | 3,859 (13.8) | 3,456 (14.2) | 403 (11.0) |
| 5–11 years | 5,281 (18.9) | 4,487 (18.5) | 794 (21.8) |
| 12–17 years | 4,186 (15.0) | 3,424 (14.1) | 762 (20.9) |
| ≥18 years | 14,622 (52.3) | 12,933 (53.2) | 1,689 (46.3) |
| Unknown age | 7 (0.03) | 7 (0.03) | 0 (0.00) |
| **Household-head sex** |  |  |  |
| Household head: Female | 1,969 (30.8) | 1,575 (28.0) | 394 (52.2) |
| Household head: Male | 3,920 (61.3) | 3,615 (64.2) | 305 (40.4) |
| Household head: Missing | 501 (7.8) | 445 (7.9) | 56 (7.4) |
| **Selected respondent characteristics** |  |  |  |
| No formal education | 2,912 (45.6) | 2,633 (46.7) | 279 (37.0) |
| Unemployed | 1,053 (16.5) | 561 (10.0) | 492 (65.2) |
| Farming | 2,624 (41.1) | 2,605 (46.2) | 19 (2.5) |

Values are n (%) unless otherwise indicated. Household percentages use all households in each column, including missing household-head sex. Roster percentages use all roster members. Selected respondent characteristics are not exhaustive. IDP, internally displaced person; SD, standard deviation.

The reconciled dataset contained 176 mortality-related reports: 175 original repeat-module records and one additional household-record adult death. Of 173 reports of death following live birth, 171 met the primary recall-period specification, after excluding two with unresolved eligibility. Three stillbirths were reported separately. Eighteen eligible deaths occurred before age five (six neonatal, six postneonatal and six aged 1–4 years); 142 were adults aged 18 years or older. Males accounted for 105 deaths (61.4%), rural residents for 115 (67.3%) and members of internally displaced households for 26 (15.2%). There were 818 reported live births. Of the nine neonatal questionnaire records, two classified as live-born lacked an affirmative response to core signs-of-life questions; investigators subsequently verified both as live-born neonatal deaths and confirmed the three stillbirths (***online supplemental methods S1*.*1***).

### Overall mortality estimates

The 171 eligible live-born deaths occurred over 10,233,813 reconstructed person-days, yielding a CMR of 0.167 deaths per 10,000 person-days (cluster-aware 95% CI 0.137 to 0.203). Humanitarian U5MR was 0.128 per 10,000 under-five person-days (95% CI 0.069 to 0.237). Adult mortality was 0.265 per 10,000 adult person-days. The stillbirth ratio was 3.65 per 1,000 reported total births; neonatal and postneonatal ratios were each 7.33 and the infant ratio 14.67 per 1,000 reported live births (***Table-2***).

**Table-2:** Mortality estimates in surveyed communities of Tigray, Ethiopia, February 2025 to January 2026.

| **Indicator** | **Events** | **Denominator** | **Estimate (exact 95% CI)** | **Cluster-aware 95% CI** |
|---|---|---|---|---|
| **Person-time rates** |  |  |  |  |
| CMR | 171 | 10,233,813 | 0.167 (0.143–0.194) | 0.137–0.203 |
| U5MR | 18 | 1,410,617 | 0.128 (0.076–0.202) | 0.069–0.237 |
| Age 1–4 | 6 | 1,109,887 | 0.054 (0.020–0.118) | NA |
| Age 5–11 | 2 | 1,928,118 | 0.010 (0.001–0.037) | NA |
| Age 12–17 | 9 | 1,529,482 | 0.059 (0.027–0.112) | NA |
| Age ≥18 years | 142 | 5,363,041 | 0.265 (0.223–0.312) | 0.216–0.325 |
| **Provisional birth-based ratios** |  |  |  |  |
| Stillbirth ratio | 3 | 821 | 3.65 (0.75–10.68) | NA |
| Neonatal mortality ratio | 6 | 818 | 7.33 (2.69–15.97) | NA |
| Postneonatal mortality ratio | 6 | 818 | 7.33 (2.69–15.97) | NA |
| Infant mortality ratio | 12 | 818 | 14.67 (7.58–25.63) | NA |

*Person-time rates per 10,000 corresponding person-days; stillbirths per 1,000 reported total births; neonatal, postneonatal and infant deaths per 1,000 reported live births. Birth-based ratios are provisional. Exact Poisson intervals condition on reconstructed denominators; cluster-aware intervals use 21 reconstructed analytical clusters. NA, not calculated; CMR, crude mortality rate; U5MR, humanitarian under-five mortality rate; CI, confidence interval.*

### Geographical mortality inequalities

The Southern Zone had the highest estimated zone-level CMR (0.268) and humanitarian U5MR (0.344). Southern and North Western zones accounted for 12 of 18 under-five deaths (66.7%) and 28.1% of under-five person-time. Displacement sites had a CMR of 0.205 and no under-five deaths (upper 95% confidence limit 0.315).

Among surveyed districts, Bora (Southern Zone) had the highest CMR (0.370, 95% CI 0.202 to 0.620) and U5MR (0.662, 95% CI 0.180 to 1.696). Asgede (North Western Zone) recorded an elevated neonatal ratio of 48.8 per 1,000 reported live births (two deaths, 41 births; 95% CI 5.9 to 176.2). Sparse events limit geographical rankings (***online supplemental tables S4 and S5; figures S4 and S5***).

### Demographic and displacement-related mortality inequalities

Male CMR exceeded female CMR (0.211 vs 0.126 per 10,000 person-days; IRR 1.68, 95% CI 1.23 to 2.28, p=0.002). Rural U5MR exceeded urban U5MR (0.180 vs 0.052; IRR 3.45, 95% CI 1.01 to 11.72, p=0.048), based on 15 and three deaths, respectively. Other crude and under-five comparisons were imprecise, especially displacement-related U5MR (one death among displaced children).

Among adults, displaced and host rates were 0.371 and 0.251 per 10,000 person-days (IRR 1.477, 95% CI 1.008 to 2.164). Sex adjustment slightly increased the IRR (1.509), whereas age and sex adjustment attenuated it (1.327, 95% CI 0.836 to 2.105, p=0.216). Older adults (≥65) represented 11.7% of displaced and 9.3% of host-community adults, and 9.6% of the overall adult roster but 53.5% of adult deaths (***Table-3*; *Figure-1***: Geographical distribution of surveyed districts/subcities and displacement host towns in Tigray, Ethiopia. Shading denotes 16 mapped polygons corresponding to 18 surveyed districts/subcities; Ayder, Hadnet and Quiha are represented by the Mekelle city polygon. Triangles denote public host-town reference locations, not camp or household coordinates. Shading does not imply complete district coverage. Western Tigray was not directly sampled. Boundaries reflect investigator-supplied 2013 E.C. (2020/21) administrative geography and do not establish current territorial control. **; *online supplemental tables S6, S7, S12 and S13***).

**Table-3:** Demographic and displacement-related mortality inequalities, February 2025 to January 2026.

| **Comparison** | **Reference rate** | **Comparison rate** | **IRR (95% CI)** | **P value** |
|---|---|---|---|---|
| **A. Crude mortality** |  |  |  |  |
| Male vs female | 0.126 | 0.211 | 1.68 (1.23–2.28) | 0.002 |
| Rural vs urban | 0.135 | 0.189 | 1.39 (0.93–2.09) | 0.101 |
| IDP vs host | 0.163 | 0.195 | 1.19 (0.84–1.69) | 0.299 |
| **B. Humanitarian U5MR** |  |  |  |  |
| Male vs female | 0.106 | 0.147 | 1.38 (0.60–3.17) | 0.426 |
| Rural vs urban | 0.052 | 0.180 | 3.45 (1.01–11.72) | 0.048 |
| IDP vs host | 0.135 | 0.068 | 0.51 (0.04–6.05) | 0.572 |
| **C. Adult mortality (≥18 years)** |  |  |  |  |
| IDP vs host, unadjusted | 0.251 | 0.371 | 1.477 (1.008–2.164) | 0.046 |
| IDP vs host, sex-adjusted | NA | NA | 1.509 (1.027–2.217) | 0.037 |
| IDP vs host, age- and sex-adjusted | NA | NA | 1.327 (0.836–2.105) | 0.216 |

Rates per 10,000 corresponding person-days. IRRs from Poisson models with log person-time offsets; finite-sample-corrected cluster-robust inference with t(20) reference distribution. Adult age categories: 18–49, 50–64 and ≥65 years. All comparisons are exploratory. NA, not applicable; IDP, internally displaced person; IRR, incidence rate ratio; CI, confidence interval.

### Probable causes of death

All 175 original VA records were individually linked to model inputs, and 171 (97.7%) had available outputs. Three outputs corresponded to stillbirths and one to a death report with unresolved recall eligibility; 167 of 171 primary eligible live-born deaths (97.7%) had outputs. Four missing outputs were among adolescents aged 12–17 years. Six eligible outputs (3.6%) were completely indeterminate and residual indeterminate probability accounted for 14.3% of the weighted distribution. Across 167 eligible outputs, leading weighted causes included other and unspecified cardiac diseases (9.2%), HIV/AIDS-related conditions (7.8%), pulmonary tuberculosis (6.6%) and renal failure (5.3%). The leading assigned causes among adults aged ≥18 (n=142) were other and unspecified cardiac diseases (10.8%), pulmonary tuberculosis (7.7%), HIV/AIDS-related conditions (7.6%), renal failure (6.2%) and severe malnutrition (4.7%); assault accounted for 3.8%. Among non-neonatal children and adolescents aged 28 days–17 years (n=19), meningitis and encephalitis (31.4%), HIV/AIDS-related conditions (12.3%) and diarrhoeal diseases (9.9%) were prominent. All six live-born neonatal deaths had outputs; birth asphyxia (46.7%), congenital malformation (16.7%) and neonatal pneumonia (14.8%) were assigned, with 21.8% indeterminate probability. Neonatal estimates are descriptive (***online supplemental tables S8 and S9; figures S1 and S2***).

### Circumstances surrounding deaths

Among 167 linked eligible live-born outputs, illness recognition (27.5%) was most frequent, followed by accessing care (20.4%), inevitability (18.6%), traditions (10.2%), emergencies (9.6%), multiple circumstances (8.4%) and perceived quality of care (5.4%). Recognition, accessing care and perceived quality together accounted for 89 outputs (53.3%), including 42/65 female deaths (64.6%) and 47/102 male deaths (46.1%). These algorithm-assigned circumstances do not establish causal determinants or preventability (***online supplemental table S10; figure S3***).

### Sensitivity analyses

Alternative deceased-person exposure approximations had negligible effects on CMR, whereas hypothetical birth and migration adjustments yielded CMRs of 0.167–0.181 and humanitarian U5MRs of 0.128–0.151. Expanding under-five roster eligibility from 3,859 to 4,412 reduced U5MR from 0.128 to 0.112. The historical restriction to 152 deaths with original in-window dates yielded a CMR of 0.149 (95% CI 0.120 to 0.185). After investigator reconciliation, alternative candidate dates and inclusion of either or both unresolved records yielded CMRs of 0.167–0.169 (171–173 deaths); U5MR was unchanged. Hypothetically excluding two confirmed live-born neonatal events yielded a U5MR of 0.113 (95% CI 0.057 to 0.228). Hypothetical removal of five roster duplicates had negligible effects. Higher male CMR retained statistical support after individual cluster exclusions and illustrative multiple-comparison adjustment; rural childhood and adjusted adult displacement contrasts remained uncertain. Scenario ranges are not confidence intervals or empirically validated demographic corrections. Excluding the same two neonatal records changed the weighted birth asphyxia fraction from 46.7% to 45.0%; extreme assumptions for four unavailable eligible VA outputs yielded combined COMCAT proportions of 52.0%–54.4%. Detailed results appear in ***online supplemental table S11 and figure S6***.

## Discussion

The CMR we estimated for February 2025 to January 2026 (0.167 deaths per 10,000 person-days) was descriptively about 16% higher than the 2019 GBD-based all-age estimate of 524 deaths per 100,000 persons per year (approximately 0.144 per 10,000 person-days).^11^ Our all-age estimate was numerically below the standardised wartime mortality rate reported by McGowan et al. among adults aged 15–49 years (21.3 deaths per 1,000 person-years, or approximately 0.584 per 10,000 person-days).^14^ These comparisons provide historical context rather than a directly comparable time series: the pre-conflict estimate falls within our cluster-aware 95% CI (0.137 to 0.203), while the wartime estimate concerns a different age group and sampling design. The historical restriction to originally in-window dates yielded a CMR of 0.149, closer to the 2019 benchmark. Following source review, the updated eligibility and date scenarios yielded 0.167–0.169, indicating little variation across these specific assumptions; the available data did not permit reliable estimation of conflict-attributable excess mortality (***online supplemental table S11G***). Earlier birth-based childhood mortality estimates also cannot be directly compared with our humanitarian U5MR of 0.128 per 10,000 under-five person-days.^12,13^ Substantial inequalities were evident in the surveyed communities. Southern and North Western zones accounted for two-thirds of under-five deaths but only 28% of under-five person-time. Higher male mortality was the most consistently supported demographic inequality; elevated mortality among rural children and displaced adults remained statistically uncertain. Individuals aged 65 years or older represented 9.6% of the adult roster but 53.5% of adult deaths. Linked VA outputs highlighted overlapping infectious, noncommunicable, nutritional and external causes, including cardiac disease, tuberculosis, HIV/AIDS, renal failure, severe malnutrition and assault. Circumstance classifications suggested possible difficulties with illness recognition, accessing care and perceived quality. Together these findings reinforce the need to examine mortality distribution and circumstances alongside aggregate rates when assessing recovery.

The community-based design enabled mortality ascertainment beyond routine facility reporting, and the inclusion of 6,390 households and 27,955 reconciled roster members supported disaggregated assessment. Population reconciliation, reconstructed person-time, cluster-aware inference and sensitivity analyses strengthened analytical transparency. Nevertheless, retrospective reporting, migration, household dissolution, survival-related selection and stigma may have introduced measurement error or under-ascertainment.^1,2,4^ Purposive selection and access constraints limit generalisability. Exposure reconstruction did not fully incorporate births, migration, membership changes or age transitions. Under-ascertainment could lower mortality estimates, while unmeasured population movements could bias rates in either direction. Alternative age classification reduced the under-five rate from 0.128 to 0.112 and materially affected some district estimates. Birth-based ratios remained provisional because the reported birth denominator does not constitute a complete birth cohort. Sparse events, multiple comparisons, residual confounding and the limited number of sampling clusters constrain inference; CIs do not capture all uncertainty arising from selection, reporting and exposure reconstruction.^22,23^ Investigator-confirmed individual VA linkage enabled age and live-birth eligibility reconciliation. Nevertheless, four eligible adolescent inputs lacked outputs, introducing age-dependent missingness; one additional adult report without an input was excluded because recall eligibility remained unresolved. Incomplete preprocessing documentation and observed indicator discrepancies may affect assigned causes. Six of 167 live-born outputs were completely indeterminate; residual indeterminate probability accounted for 14.3% of the distribution. Probable causes are algorithm-derived assignments, not clinical diagnoses; circumstances assignments do not establish causal determinants or preventability.^18,19^ Without a comparable counterfactual baseline or longitudinal observations, we cannot estimate conflict-attributable excess mortality or establish a recovery trajectory. Investigators verified in-period eligibility for 19 reconciled reports and approved the primary reconstruction; two exact dates remained conditional working assumptions and two reports were excluded due to unresolved recall eligibility. Incomplete demographic histories and retrospective reporting remain limitations. Investigators verified the two previously ambiguous neonatal records as live-born; their hypothetical exclusion illustrates the sensitivity of the under-five estimate to event classification.

Our findings extend evidence on mortality and health-system disruption in wartime and early post-agreement Tigray.^6,9,12,13,14,24^ Higher male mortality accords in direction with the diaspora survey, although demographic composition and potential mechanisms differ.^14^ Rural childhood mortality also merits investigation given earlier rural disadvantage and disrupted maternal and child healthcare during the conflict.^13,25,26^ The small number of childhood deaths and sensitivity to multiple-comparison adjustment limit confirmatory interpretation. Crude adult mortality was approximately 48% higher among displaced than host-community adults; adjustment for age and sex attenuated the association (IRR 1.33, 95% CI 0.84 to 2.10), suggesting demographic composition may partly explain the difference, without establishing an independent displacement effect. The concentration of adult deaths among older people underscores the relevance of age-inclusive humanitarian care.^27^ Cardiac diseases, pulmonary tuberculosis, HIV/AIDS, renal failure and severe malnutrition among adults with linked VA outputs indicate overlapping communicable, chronic and nutritional burdens, consistent with pre-conflict evidence from northern Ethiopia.^28^ Wartime reductions in recorded utilisation of chronic disease treatment and early post-agreement evidence of starvation-related mortality highlight the need to sustain essential services.^9,29^ Differences in VA methods and case selection prevent conclusions about changes in cause fractions. Meningitis and encephalitis and diarrhoeal diseases among children and adolescents highlight continuing child healthcare needs. Birth asphyxia was prominent among six neonatal deaths, consistent with earlier neonatal mortality evidence from Tigray, although the small number precludes precise cause-specific inference.^12^ Recognition, accessing care and perceived quality should be understood within structural barriers rather than attributed to household failures.^19,30^ Continuing displacement and humanitarian assistance constraints were documented during the recall period.^10,31^ Systemic non-recovery offers an interpretive framework for considering persistent functional deficits alongside resilience and partial service restoration; it does not establish the mechanisms underlying individual deaths.^8,32,33^

Although the estimates are specific to the surveyed communities and recall period, several methodological lessons are transferable. Inaccessible Western Tigray illustrates how geographical exclusion can determine whose deaths become visible; displaced populations originating there cannot represent those who remain. Absence of mortality information is not evidence of absence of need. Reconstructed denominators and conventional statistical intervals cannot fully capture uncertainty associated with population movements, ascertainment and geographical coverage.^1,2,4^ Future surveys should document population entry and exit, births, age units, signs of life, household membership and sampling-unit selection, and retain consistent identifiers linking death reports and VA outputs. Transparent indicator mapping and retention of indeterminate probabilities would strengthen reproducibility.^5,18^ Local research governance, confidentiality and respectful engagement with bereaved households are essential. Further work should evaluate the relationship between population vulnerability, institutional functionality and the capacity to document mortality, rather than assume the systemic non-recovery framework has been empirically established.

These findings support geographically differentiated and age-inclusive humanitarian assistance. Elevated mortality in individual communities warrants targeted assessment, not definitive rankings. Rural maternal, newborn and child healthcare, immunisation, nutrition, emergency referral, continuity of communicable and noncommunicable disease treatment, and accessible services for displaced and host populations merit attention.^25,26,27,29^ Humanitarian needs should not be inferred solely from statistical significance, and host communities should not be treated as unaffected comparators. Restoration of health infrastructure should be accompanied by attention to affordability, transportation, workforce capacity, livelihoods and social protection. Renewed insecurity and disruptions to markets and transport reported in September 2026 reinforce the relevance of sustained recovery monitoring; these later developments cannot explain deaths during the recall period.^34^ Sustainable surveillance should integrate community death notification, facility reporting, medical certification and standardised VA within strengthened CRVS systems.^3,5^ Longitudinal research combining mortality surveillance with healthcare functionality, displacement, food security, livelihoods and institutional capacity could assess recovery trajectories and investigate inequality mechanisms. Equitable recovery requires responding to the distribution of mortality as well as monitoring its overall level.

## Declarations

## Acknowledgements

We thank the Tigray Regional Health Bureau, district health offices, local authorities, community leaders, participating households, particularly bereaved families, field supervisors, data collectors, verbal autopsy interviewers and the data management team for their contributions. We also thank Saeed Rahman and Alinoor Mohamed from IMPACT Initiatives for their valuable contributions and support during the research and manuscript development.

## Contributors

All authors contributed to the interpretation of findings and critical revision of the manuscript. Afework Mulugeta, Haftu Gebrehiwot and Dawit Gebregziabher contributed to conceptualisation and study design, guided data collection and field supervision, and led manuscript drafting. Afework Mulugeta and Haftu Gebrehiwot led data management, statistical analysis and verbal autopsy analysis. Jennifer Palmer contributed to methodological review, interpretation and critical revision. All authors agree to be accountable for all aspects of the work. The updated manuscript is subject to renewed approval by all authors. Prof.Afework Mulugeta is the guarantor and accepts overall responsibility for the integrity of the study and manuscript.

### Declaration of generative artificial intelligence use

ChatGPT (OpenAI) assisted with manuscript organisation, language refinement, record reconciliation, statistical code development and review, and reference checking. Numerical estimates were generated using conventional statistical calculations. The investigators authorised the revised analytical specification and confirmed the original verbal autopsy export order; all authors retain responsibility for the scientific content and interpretation.

### Funding

This study was funded by the UK Humanitarian Innovation Hub (UKHIH)/Elrha through the Mortality Estimation Systems Innovation Partnerships initiative. Elrha is funded by the UK government’s Foreign, Commonwealth & Development Office (FCDO) through its Global Research and Technology Development portfolio. The funder had no role in study design, data collection, analysis, interpretation, manuscript preparation or submission decisions.

### Ethics approval

Ethical approval was obtained from the Institutional Review Board of the College of Health Sciences, Mekelle University (MU-IRB 2688/55; 4 December 2025). Administrative permissions and informed consent were obtained; voluntary participation, confidentiality and culturally sensitive procedures were emphasised.

### Patient consent for publication

Not applicable. No identifiable individual case details or images are included.

### Data availability statement

Individual household and mortality records are not publicly available because of ethical and confidentiality considerations. Sharing de-identified data on reasonable request is subject to institutional and ethics approval and the approved controlled access arrangements. Analysis code and aggregate outputs may be shared subject to the same governance requirements.

## References

1. Checchi F, Warsame A, Treacy-Wong V, et al. Public health information in crisis-affected populations: a review of methods and their use for advocacy and action. Lancet. 2017 Nov 18;390(10109):2297–313. doi:10.1016/S0140-6736(17)30702-X.

2. Checchi F, Roberts L. Documenting Mortality in Crises: What Keeps Us from Doing Better? PLoS Med. 2008 Jul;5(7):e146. doi:10.1371/journal.pmed.0050146.

3. de Savigny D, Riley I, Chandramohan D, et al. Integrating community-based verbal autopsy into civil registration and vital statistics (CRVS): system-level considerations. Glob Health Action. 2017;10(1):1272882. doi:10.1080/16549716.2017.1272882.

4. Cairns KL, Woodruff BA, Myatt M, et al. Cross-sectional survey methods to assess retrospectively mortality in humanitarian emergencies. Disasters. 2009;33(4):503–21. doi:10.1111/j.1467-7717.2008.01085.x.

5. World Health Organization. Verbal autopsy standards: the 2022 WHO verbal autopsy instrument [Internet]. Geneva: WHO; 2023. Available from: https://cdn.who.int/media/docs/default-source/classification/other-classifications/autopsy/2022-va-instrument/verbal-autopsy-standards_2022-who-verbal-autopsy-instrument_v1.1_for-publication.pdf

6. Gesesew H, Berhane K, Siraj ES, et al. The impact of war on the health system of the Tigray region in Ethiopia: an assessment. BMJ Glob Health. 2021 Nov 23;6(11):e007328. doi:10.1136/bmjgh-2021-007328.

7. African Union. Press release: cessation of hostilities agreement between the Government of Ethiopia and the Tigray People’s Liberation Front [Internet]. 2 November 2022. Available from: https://amaniacra-et.peaceau.org/uploads/press-release-cessation-of-hostilities-pretoria-2-11-2022.pdf

8. Tequare MH, Bou-Orm I, Gebreslassie F, Witter S, Bertone MP. Mapping resilience in conflict and recovery: a systems analysis of the health sector in Ethiopia’s Tigray region (2020–2025). SSM Health Syst. 2026;6:100184. doi:10.1016/j.ssmhs.2026.100184.

9. Haileselassie M, Kahsay H, Teklemariam T, et al. Starvation remains the leading cause of death in Tigray, northern Ethiopia, after the Pretoria deal: a call for expedited action. BMC Public Health. 2024;24:3413. doi:10.1186/s12889-024-20932-9.

10. UNICEF. Ethiopia humanitarian situation report No. 6 (end of year): January–December 2025. UNICEF; 2026. p.2. Available from: https://www.unicef.org/media/178666/file/Ethiopia-Humanitarian-Situation-Report-No.6-%28End-of-Year%29-31-December-2025.pdf.pdf

11. Ethiopian Public Health Institute, National Data Management Center for Health, Burden of Disease Unit. Tigray Region Health Atlas, 2021. Ethiopia: EPHI; 2021. p. 10. Available from: https://share-net-ethiopia.org/wp-content/uploads/2022/04/Tigray20Region_Health20Atlas202021.pdf

12. Tsadik M, Legesse AY, Teka H, et al. Neonatal mortality during the war in Tigray: a cross-sectional community-based study. Lancet Glob Health. 2024;12(5):e868–74. doi:10.1016/S2214-109X(24)00057-3.

13. Abreha BB, Fisseha G, Tsadik M, et al. Under-five mortality during the war in Tigray: a community-based study. Confl Health. 2024;18:55. doi:10.1186/s13031-024-00614-4.

14. McGowan CR, Cassidy-Seyoum SA, Ekoriko P, et al. Conflict-attributable mortality in Tigray Region, Ethiopia: evidence from a survey of the Tigrayan diaspora. Popul Health Metr. 2025;23:19. doi:10.1186/s12963-025-00380-2.

15. SMART. Measuring mortality, nutritional status, and food security in crisis situations: SMART methodology manual. Version 2. 2017. Available from: https://smartmethodology.org/survey-planning-tools/smart-methodology/

16. United Nations High Commissioner for Refugees. Guidelines for mortality surveillance: a practical guide for collecting, reporting, and using surveillance data for estimating mortality in refugee settings. Geneva: UNHCR; 2023. Available from: https://www.unhcr.org/uk/sites/uk/files/2023-06/guidelines-for-mortality-surveillance_1.pdf

17. Central Statistical Agency (CSA) [Ethiopia], ICF. Ethiopia Demographic and Health Survey 2016. Addis Ababa, Ethiopia, and Rockville, MD: CSA and ICF; 2016. Available from: https://dhsprogram.com/pubs/pdf/FR328/FR328.pdf

18. Byass P, Hussain-Alkhateeb L, D’Ambruoso L, et al. An integrated approach to processing WHO-2016 verbal autopsy data: The InterVA-5 model. BMC Med. 2019 May 30;17(1):102. doi:10.1186/s12916-019-1333-6.

19. D’Ambruoso L, Price J, Cowan E, et al. Refining circumstances of mortality categories (COMCAT): a verbal autopsy model connecting circumstances of deaths with outcomes for public health decision-making. Glob Health Action. 2021;14(sup1):2000091. doi:10.1080/16549716.2021.2000091.

20. Garwood F. Fiducial limits for the Poisson distribution. Biometrika. 1936;28(3–4):437–42. doi:10.1093/biomet/28.3-4.437.

21. Breslow NE, Day NE. Statistical methods in cancer research. Volume II: The design and analysis of cohort studies. IARC Sci Publ. 1987;(82):1–406.

22. Cameron AC, Miller DL. A practitioner’s guide to cluster-robust inference. J Hum Resour. 2015;50(2):317–72. doi:10.3368/jhr.50.2.317.

23. MacKinnon JG, Nielsen MØ, Webb MD. Cluster-robust inference: a guide to empirical practice. J Econom 2023;232:272–99. doi:10.1016/j.jeconom.2022.04.001.

24. Legesse AY, Tseghay HT, Abraha HE, et al. Maternal mortality during war time in Tigray, Ethiopia: a community-based study. BJOG. 2024;131(6):786–794. doi:10.1111/1471-0528.17677.

25. Tsadik M, Teka H, Gebremichael MW, et al. Armed conflict and maternal health service utilization in Ethiopia’s Tigray Region: a community-based survey. BMC Public Health. 2024;24:2840. doi:10.1186/s12889-024-20314-1.

26. Tsadik M, Gebretnsae H, Ayalew A, et al. Child health services and armed conflict in Tigray, North Ethiopia: a community-based study. Confl Health. 2023;17:47. doi:10.1186/s13031-023-00545-6.

27. van Boetzelaer E, Rathod L, Keating P, et al. Health needs of older people and age-inclusive health care in humanitarian emergencies in low-income and middle-income countries: a systematic review. Lancet Healthy Longev. 2025;6(1):100663. doi:10.1016/j.lanhl.2024.100663.

28. Melaku YA, Sahle BW, Tesfay FH, et al. Causes of death among adults in northern Ethiopia: evidence from verbal autopsy data in health and demographic surveillance system. PLoS One. 2014;9(9):e106781. doi:10.1371/journal.pone.0106781.

29. Gebrehiwet TG, Abebe HT, Woldemichael A, et al. War and health care services utilization for chronic diseases in rural and semiurban areas of Tigray, Ethiopia. JAMA Netw Open. 2023;6(8):e2331745. doi:10.1001/jamanetworkopen.2023.31745.

30. Thaddeus S, Maine D. Too far to walk: maternal mortality in context. Soc Sci Med. 1994;38(8):1091–110. doi:10.1016/0277-9536(94)90226-7.

31. FEWS NET. Ethiopia key message update January 2026: emergency (IPC Phase 4) likely as food access declines in lowland East Hararghe. FEWS NET; 2026. Available from: https://fews.net/east-africa/ethiopia/key-message-update/january-2026

32. Kruk ME, Myers M, Varpilah ST, et al. What is a resilient health system? Lessons from Ebola. Lancet. 2015;385(9980):1910–2. doi:10.1016/S0140-6736(15)60755-3.

33. Blanchet K, Nam SL, Ramalingam B, et al. Governance and capacity to manage resilience of health systems: towards a new conceptual framework. Int J Health Policy Manag. 2017;6(8):431–5. doi:10.15171/ijhpm.2017.36.

34. FEWS NET. Ethiopia key message update September 2026–January 2027: conflict escalates rapidly in Tigray as delayed meher harvest extends lean season. FEWS NET; 2026. Available from: https://fews.net/east-africa/ethiopia/key-message-update/september-2026

