## Supplemental Methods, Tables and Figures for "Mortality levels, inequalities and probable causes of death in conflict-affected Tigray, Ethiopia: a retrospective household survey with linked verbal autopsy"

### Online supplemental material

#### Section S1. Supplemental methods

##### S1.1. Population and mortality event reconciliation

###### S1.1.1. Household and individual population reconciliation

Household-level and individual-level records were reconciled before constructing analytical datasets. Unique household identifiers were used to link household characteristics, individual population rosters and reported mortality events. Identifiers were examined for duplication, inconsistent formatting and incomplete linkage. The two original household exports contained 6,390 unique submission identifiers; all included submissions recorded consent. Recorded questionnaire, start, end and submission dates span 25 February to 10 March 2026, in contrast to the dates in the earlier draft. Actual fieldwork timing cannot be established from electronic timestamps alone; household approach/refusal logs are unavailable. The April 2026 project report describes implementation in March, consistent with the electronic dates at month level, but it is not an exact field log. The questionnaire used Yekatit 2017 to Yekatit 2018 for the recall window; the fixed Gregorian analytical interval was adopted for the investigator-confirmed eligibility analysis.

For household $h$, the discrepancy between reported household size and reconstructed roster was defined as:

$$\Delta_h = N_h^{\text{roster}} - N_h^{\text{reported}}$$

A zero discrepancy indicates agreement; positive and negative values indicate larger and smaller reconstructed rosters, respectively. The overall roster population was calculated as:

$$N = \sum_{h=1}^{H} N_h^{\text{roster}}$$

where $H$ denotes participating households. Three totals were considered: the original manuscript population (27,951), reported household sizes (27,953) and reconstructed roster (27,955). The latter was adopted because it permitted individual classification by age, sex, residence and household displacement status. Residual discrepancies were documented rather than resolved through unsupported imputation.

###### S1.1.2. Age standardisation and classification

Recorded ages were converted to approximate years according to their measurement units:

$$A_i = \begin{cases} a_i/365.25 & \text{days} \\ a_i/12 & \text{months} \\ a_i & \text{years} \end{cases}$$

where $a_i$ is recorded age and $A_i$ is standardised age. Ambiguous or missing age units were examined separately. Seven roster members with unknown age were retained only in all-age denominators. The working under-five population comprised 3,859 individuals; the expanded sensitivity classification comprised 4,412. The expanded classification was not treated as a definitively corrected population. The expanded classification tests uncertainty in age units and eligibility; the same 18 under-five deaths were retained, altering the exposure denominator only.

Infant and under-five categories are nested rather than mutually exclusive.

###### S1.1.3. Mortality event reconciliation

Mortality records were reconciled across household and age-specific modules and supplementary records using household identifiers, age, sex, birth and death dates, event classification and signs of life.

The recall period was 1 February 2025 to 31 January 2026 (365 days). The prior correction register documents investigator-supplied verification of 31 flagged events. Before those corrections, 12 events had dates outside recall and 10 had missing dates; 26 recorded death-date values changed in the reconciled file. The previous working cohort comprised 173 live-born death reports and three stillbirths. A further review of the 21 original-date-discrepant live-born reports established in-period eligibility for 19; 17 have matching revised working dates, while two retained previous dates as exposure assumptions with both alternatives tested. Two reports with unresolved recall eligibility were excluded from the primary cohort, and their inclusion examined in sensitivity analyses. The investigators confirmed the revised specification and securely retained supporting evidence. Of the 175 original adult, child and neonatal repeat-module rows, 151 were adult, 15 child and nine neonatal; one additional adult household event was subsequently included. All 175 original repeat-module rows were linked to InterVA inputs using investigator-confirmed export order; outputs were matched by model ID. All 151 adult, 15 child and nine neonatal original repeat rows documented affirmative VA consent; the separate adult death form also documented affirmative consent. Four neonatal questionnaire records had an affirmative response to at least one of the core cry, movement or breathing questions. Three recorded all three responses as negative and the born-dead item as affirmative. The remaining two lacked an affirmative response to the core questions, but the born-dead item was negative; investigators confirmed both as live-born after verification and confirmed the three stillbirths. Three stillbirths had outputs and were excluded from the primary live-born cause and circumstance distributions. The additional adult household event had no archived input.

$$E_j = I(t_0 \leq t_j \leq t_1) I(L_j = 1)$$

Here $t_0, t_1$ are recall boundaries, $t_j$ is the death date, $L_j = 1$ indicates death following live birth, and $I$ is an indicator function. The primary sum is restricted to records with investigator-adjudicated in-period eligibility; the two unresolved reports are excluded before applying this indicator.

$$D = \sum_{j=1}^{J} E_j$$

Of 176 mortality-related events, 173 were reports of death following live birth and three were stillbirths. Of these, 171 live-born deaths entered the primary mortality numerator; the two unresolved reports and stillbirths were excluded.

##### S1.1.4. Analytical datasets

The survey has 176 mortality-related events; 175 original repeat-module rows were linked to 175 VA inputs by investigator-confirmed order. Of 171 archived outputs, 167 corresponded to eligible live-born deaths, one to an unresolved live-born report and three to stillbirths. The additional adult report without an input was excluded for unresolved eligibility; four eligible adolescent inputs lacked outputs. See tables S1–S3, S8 and figure S1.

#### S1.2. Mortality indicator definitions and person-time reconstruction

##### S1.2.1. General formulation

$$MR_g = \frac{D_g}{T_g} \times K$$

where $D_g$ is eligible deaths, $T_g$ is corresponding person-time and $K = 10{,}000$ for humanitarian rates expressed per 10,000 person-days.

##### S1.2.2. Primary person-time reconstruction

Complete birth, migration, household entry and departure histories were unavailable. Surviving roster members were assigned 365 days; deceased persons aged one year or older contributed from recall start to death, and infants from birth when within recall and consistent with observed age, or recall start otherwise. Two implausible adult birth dates coinciding with death dates were disregarded, adding 352 person-days to the previous reconstruction. Roster-only exposure was $27,955 \times 365 = 10,203,575$ person-days; 30,238 eligible deceased-person days were added, yielding 10,233,813. Investigators verified roster membership and approved the revised primary denominator after date reconciliation and exclusion of two unresolved reports; their added exposure was removed and the roster remained fixed. Five potential demographic matches were evaluated in a hypothetical duplicate-removal sensitivity analysis, not applied as additional corrections.

Calendar days were counted inclusively. The infant birth-date rule is conditional on available, plausible dates; age and household classifications remained fixed.

$$T_g = N_g R + \sum_{j=1}^{D_g} \tau_j$$

Age, residence and displacement classifications were treated as fixed. The reconstruction does not fully account for births among survivors, migration or age transitions; exposures are approximate.

##### S1.2.3. Midpoint approximation

$$T_g^{\text{mid}} = R \left( N_g + \frac{D_g}{2} \right)$$

$$MR_g^{\text{mid}} = \frac{D_g}{T_g^{\text{mid}}} \times 10,000$$

This alternative assumes half-period exposure for deceased individuals and may be inappropriate for infants born during recall.

##### S1.2.4. Crude mortality rate

CMR = 171 / 10,233,813 × 10,000 = 0.167093 deaths per 10,000 person-days.

##### S1.2.5. Humanitarian under-five mortality rate

$$U5MR = \frac{D_{<5}}{T_{<5}} \times 10,000 = \frac{18}{1,410,617} \times 10,000 = 0.12760$$

The denominator is under-five person-time, not total person-time. This differs from the conventional probability of dying before age five per 1,000 live births.

##### S1.2.6. Age-specific mortality

$$ASMR_a = \frac{D_a}{T_a} \times 10,000$$

$$AMR = \frac{D_{\geq 18}}{T_{\geq 18}} \times 10,000$$

The same formulation applies to sex, residence and displacement groups. Adult exposure and age distributions are in tables S12 and S13.

##### S1.2.7. Birth-based indicators

Let $B_L$ and $B_S$ denote reported live births and stillbirths, and $D_N, D_{PN}, D_I$ neonatal, post-neonatal and infant deaths.

$$SBR = \frac{B_S}{B_L + B_S} \times 1,000$$

$$NMR = \frac{D_N}{B_L} \times 1{,}000$$

$$PNMR = \frac{D_{PN}}{B_L} \times 1{,}000$$

$$IMR = \frac{D_I}{B_L} \times 1{,}000, \qquad D_I = D_N + D_{PN}$$

Stillbirths are expressed per 1,000 total births; the remaining indicators are per 1,000 reported live births. These are retrospective period ratios, not birth-cohort probabilities.

#### S1.3. Statistical modelling and uncertainty estimation

##### S1.3.1. Descriptive analysis

Categorical variables were summarised using frequencies and percentages, and continuous variables using means and standard deviations where appropriate.

$$\bar{N} = \frac{1}{H} \sum_{h=1}^{H} N_h$$

$$SD_N = \sqrt{\frac{\sum_{h=1}^{H} (N_h - \bar{N})^2}{H - 1}}$$

$$P_k = \frac{n_k}{N_k} \times 100$$

Household, respondent and individual characteristics use their corresponding denominators. Missing values were reported explicitly where available.

##### S1.3.2. Exact Poisson confidence intervals

$$D_g \sim \text{Poisson}(\lambda_g T_g)$$

For positive counts, exact two-sided limits were:

$$L_g = \frac{\chi^2_{2D_g, \alpha/2}}{2T_g} K, \qquad U_g = \frac{\chi^2_{2(D_g+1), 1-\alpha/2}}{2T_g} K$$

where the chi-square subscript identifies degrees of freedom and quantile probability, and $\alpha = 0.05$. For zero counts:

$$L_g = 0, \qquad U_g = \frac{-\ln(0.025)}{T_g} K = \frac{3.688879}{T_g} K$$

Intervals are conditional on approximate exposures or reported birth denominators and do not incorporate clustering, denominator uncertainty or under-ascertainment.

##### S1.3.3. Unadjusted incidence rate ratios

$$IRR = \frac{D_1/T_1}{D_0/T_0}$$

Reference categories were female sex, urban residence and host-community membership. An IRR above one indicates higher observed mortality in the comparison group.

##### S1.3.4. Poisson regression

$$Y_i \sim \text{Poisson}(\mu_i)$$

$$\log(\mu_i) = \log(T_i) + \beta_0 + \beta_1 X_i$$

$$\mu_i = T_i \exp(\beta_0 + \beta_1 X_i), \qquad \widehat{IRR} = \exp\left(\hat{\beta}_1\right)$$

Here $Y_i$ is the death count, $T_i$ is exposure, $X_i$ is the comparison indicator and $\beta_1$ is the log IRR. Separate unadjusted models examined sex, residence and displacement for CMR and U5MR.

##### S1.3.5. Cluster-robust variance

The 21 analytical clusters were constructed from geographical and sampling identifiers. For covariate vector $\mathbf{x}_i$, cluster score and information matrix were: Investigators confirmed that these correspond to the original 12 rural villages, six urban neighbourhoods and three displacement sites. Model strata with zero exposure were excluded. Reproduction used a direct Poisson likelihood implementation and household-cell cluster scores, CR1 variance correction and t inference. An independent computational audit of the updated scenarios reproduced coefficients, intervals and p values to numerical precision.

$$\mathbf{U}_g = \sum_{i \in g} \mathbf{x}_i \, (Y_i - \hat{\mu}_i)$$

$$\mathbf{A} = \sum_{i=1}^{n} \hat{\mu}_i \, \mathbf{x}_i \mathbf{x}_i^{\mathsf{T}}$$

$$\widehat{\mathbf{V}}_{CR1} = c \mathbf{A}^{-1} \left( \sum_{g=1}^{G} \mathbf{U}_g \, \mathbf{U}_g^{\mathsf{T}} \right) \mathbf{A}^{-1}$$

$$c = \frac{G}{G-1} \frac{n-1}{n-p}$$

where $G$ is cluster count, $n$ analytical observations and $p$ estimated parameters.

$$SE_k = \sqrt{\hat{V}_{CR1,kk}}$$

$$CI_{95\%} = \left[ \exp\left(\hat{\beta}_k - t_{G-1,0.975} SE_k\right), \exp\left(\hat{\beta}_k + t_{G-1,0.975} SE_k\right) \right]$$

$$t_k = \frac{\hat{\beta}_k}{SE_k}, \qquad p_k = 2\left[1 - F_{t_{G-1}}(|t_k|)\right]$$

For 21 clusters the reference distribution has 20 degrees of freedom. Small cluster counts and sparse events limit inference.

##### S1.3.6. Adult displacement models

Model 1 (unadjusted):

$$\log(\mu_i) = \log(T_i) + \beta_0 + \beta_1 IDP_i$$

Model 2 (sex-adjusted):

$$\log(\mu_i) = \log(T_i) + \beta_0 + \beta_1 IDP_i + \beta_2 Male_i$$

Model 3 (age- and sex-adjusted):

$$\log(\mu_i) = \log(T_i) + \beta_0 + \beta_1 IDP_i + \beta_2 Male_i$$

$$+ \beta_3 I(50 \leq A_i < 65) + \beta_4 I(A_i \geq 65)$$

Reference categories were host membership, female sex and age 18–49 years. The adjusted IRRs were 1.477 (unadjusted), 1.509 (sex), 1.327 (age and sex) and 1.379 (age, sex and residence). These exploratory associations are not causal effects.

##### S1.3.7. Cluster-aware absolute rate intervals

$$\hat{\lambda} = \frac{\sum_g D_g}{\sum_g T_g}, \qquad u_g = D_g - \hat{\lambda} T_g$$

$$\widehat{\mathrm{Var}}\left(\log \hat{\lambda}\right) = \frac{G}{G-1} \frac{\sum_g u_g^2}{\left(\sum_g D_g\right)^2}$$

$$SE = \sqrt{\widehat{\mathrm{Var}}\left(\log \hat{\lambda}\right)}$$

$$L = K \hat{\lambda} \exp\left(-t_{G-1,0.975} SE\right)$$

$$U = K \hat{\lambda} \exp\left(t_{G-1,0.975} SE\right)$$

These sensitivity intervals address within-cluster dependence, not exposure uncertainty.

##### S1.3.8. Interpretation and generalisability

Comparisons were exploratory and interpreted using effect magnitude, direction, precision and sensitivity rather than significance thresholds alone. No primary multiplicity correction or sampling weights were applied. Purposive district selection and unavailable sampling probabilities preclude design-based inference for all Tigray. Cluster adjustment does not correct selection bias, confounding or exposure error.

#### S1.4. Verbal autopsy processing and cause-specific mortality fractions

##### S1.4.1. Preparation

The field protocol reported the WHO 2022 instrument. The archived InterVA-compatible raw and cleaned inputs had identical 175 identifiers. Among 351 shared indicators, raw labels were converted to numeric values; 59 recorded Y values became 0, two N values became 1 and 88 cleaned indicator values were missing (86 raw N and two raw 1). Four indicator columns were added and two removed. A documented item-level transformation rule is needed to determine whether these changes are appropriate. All 171 outputs recorded low malaria and HIV settings (l/l); the original software version and exact local WHO form were not recovered. Investigators confirmed that input generation retained the source order of 151 adult, 15 child and nine neonatal rows. Source table indices and submission IDs aligned across the two original workbooks; all 175 input sex indicators and all 171 demographic output sex labels matched survey sex. A check of WHO question-number-matched raw indicators found agreement for 990 of 1,004 paired known yes/no responses, including all 493 paired responses for injury, fever and cough and all 32 paired neonatal signs-of-life/born-dead responses. Fourteen paired responses disagreed and 178 had a known value on only one side, reflecting unresolved indicator mapping or encoding issues. These checks corroborate linkage, not full preprocessing validity or a rerun of InterVA-5.

$$P_{\mathrm{output}} = \frac{N_{\mathrm{output}}}{N_{\mathrm{input}}} \times 100 = \frac{171}{175} \times 100 = 97.71\%$$

The four missing model outputs corresponded to adolescents aged 12–17 years; an additional adult report had no VA input and was excluded from the primary analysis because recall eligibility remained unresolved. All 175 original input IDs were linked to survey rows. After excluding three stillbirth outputs and one output from an unresolved report, 167 of 171 eligible live-born deaths had outputs (97.7%). Missing outputs were not automatically classified as indeterminate.

##### S1.4.2. Probabilistic assignment

Conceptually, Bayes’ theorem expresses cause assignment as:

$$P(C_k \mid \mathbf{S}_i) = \frac{P(\mathbf{S}_i \mid C_k)P(C_k)}{\sum_{\ell=1}^{K} P(\mathbf{S}_i \mid C_\ell)P(C_\ell)}$$

Here $C_k$ is candidate cause, $\mathbf{S}_i$ observed indicators, and the terms represent likelihood, prior and posterior probabilities. This is conceptual, not a reproduction of InterVA-5 internal rules. Available outputs contained up to three assigned causes and residual indeterminate probability.

##### S1.4.3. Probability-weighted fractions

$$p_{ij} = \frac{LIK_{ij}}{100}, \qquad w_{ik} = \sum_{j=1}^{3} p_{ij}\, I(C_{ij} = k)$$

$$CSMF_k = \frac{1}{N}\sum_{i=1}^{N} w_{ik}$$

$$CSMF_k(\%) = \frac{100}{N}\sum_{i=1}^{N} w_{ik}$$

Here $p_{ij}$ is the reported probability of assigned cause $j$ for record $i$, and $w_{ik}$ its contribution to cause $k$. This retains secondary and tertiary assignments.

##### S1.4.4. Indeterminate probability

$$r_i = 1 - \sum_{j=1}^{3} p_{ij} = \frac{INDET_i}{100}$$

$$CSMF_{\text{indet}} = \frac{1}{N}\sum_{i} r_i$$

$$\sum_{k=1}^{K} CSMF_k + CSMF_{\text{indet}} = 1$$

$$P_{\text{complete indet}} = \frac{\sum_i I(r_i = 1)}{N} \times 100 = \frac{6}{167} \times 100 = 3.59\%$$

Six of the 167 eligible live-born deaths with outputs were completely indeterminate (3.59%); residual indeterminate probability accounted for 14.35% of the weighted fraction.

##### S1.4.5. Primary-cause frequencies

$$n_k^{\text{primary}} = \sum_{i} I(C_{i1} = k), \qquad P_k^{\text{primary}} = \frac{n_k^{\text{primary}}}{N} \times 100$$

Records without primary cause were retained separately. Primary frequencies and weighted fractions can produce different rankings; weighted distributions were adopted for the working manuscript.

##### S1.4.6. Age-specific distributions

$$CSMF_{ka} = \frac{\sum_i I(A_i = a) w_{ik}}{\sum_i I(A_i = a)} = \frac{1}{N_a}\sum_{i \in a} w_{ik}$$

Age at death and live-birth eligibility were taken from reconciled survey records, not model metadata. Eligible live-born outputs were grouped into adults aged ≥18 years (n=142), non-neonatal children and adolescents aged 28 days–17 years (n=19) and neonates aged <28 days (n=6). All six live-born neonates were linked to outputs and the three stillbirths were excluded. Model age metadata were not used; the archived neonatal label has an ambiguous age unit (<=28mths). Table S9 presents the full weighted distributions.

##### S1.4.7. Interpretation

Probable causes are not clinically certified diagnoses. Weighted aggregation preserves reported model uncertainty but does not fully quantify symptom reporting, preprocessing, prevalence settings, age-dependent missing records or possible source/preprocessing measurement errors. CSMFs are not cause-specific population mortality rates.

#### S1.5. Circumstances of mortality classification

##### S1.5.1. COMCAT framework

COMCAT assignments from InterVA-5 complement biomedical causes. Original labels were mapped to descriptive manuscript terminology.

These are algorithm-derived classifications, not independently established causal explanations.

##### S1.5.2. Conceptual classification

$$q_{ik} = P(Z_i = k \mid \mathbf{V}_i), \qquad \sum_{k=1}^{6} q_{ik} = 1$$

$$\hat{Z}_i = \begin{cases} \underset{k}{\operatorname{argmax}} q_{ik} & \underset{k}{\max} q_{ik} > 0.5 \\ \text{Multiple} & \text{otherwise} \end{cases}$$

Here $\mathbf{V}_i$ denotes relevant indicators. The published conceptual threshold rule is shown; the analysis used existing assignments, not an independent implementation.

##### S1.5.3. Assigned frequencies

$$n_k = \sum_i I\left(\hat{Z}_i = k\right), \qquad \hat{\pi}_k = \frac{n_k}{N}, \qquad P_k = 100\hat{\pi}_k$$

For recognition, $46/167 \times 100 = 27.54\%$. Full probability vectors were unavailable; assigned-category frequencies were used.

##### S1.5.4. Exploratory aggregation

Let $\mathcal{H}$ contain recognition, accessing care and perceived quality of care.

$$n_{\mathcal{H}} = \sum_i I\left(\hat{Z}_i \in \mathcal{H}\right)$$

$$P_{\mathcal{H}} = \frac{n_{\mathcal{H}}}{N} \times 100 = \frac{46 + 34 + 9}{167} \times 100 = 53.29\%$$

This is not a validated separate COMCAT category, attributable fraction or estimate of preventable deaths.

##### S1.5.5. Demographic stratification

$$P_{kg} = \frac{\sum_i I\left(\hat{Z}_i = k\right) I(G_i = g)}{\sum_i I(G_i = g)} \times 100$$

Sex and age stratification use linked survey characteristics among eligible live-born deaths with available outputs, not population risks. Geography and displacement stratification were not undertaken because of sparse events and small cell sizes. See table S10 and figure S3.

### S1.6. Sensitivity and robustness analyses

#### S1.6.1. Population denominators

$$T^{(s)} = N^{(s)}R + \sum_{j=1}^{D} \tau_j$$

$$MR^{(s)} = \frac{D}{T^{(s)}} \times 10{,}000$$

$$RC^{(s)} = \frac{MR^{(s)} - MR^{(0)}}{MR^{(0)}} \times 100$$

Alternative population totals were examined holding deaths and deceased exposure constant.

#### S1.6.2. Exposure approximation

$$RC_{\text{exposure}} = \frac{MR_{\text{mid}} - MR_{\text{date}}}{MR_{\text{date}}} \times 100$$

Agreement does not demonstrate absence of denominator bias because both methods share survivor exposure assumptions.

#### S1.6.3. Under-five age classification

$$U5MR_{\text{working}} = \frac{D_{<5}}{T_{<5}^{\text{working}}} \times 10{,}000$$

$$U5MR_{\text{expanded}} = \frac{D_{<5}}{T_{<5}^{\text{expanded}}} \times 10{,}000$$

$$RC_{U5} = \frac{0.111631 - 0.127604}{0.127604} \times 100 \approx -12.52\%$$

Geographical comparisons identified sensitivity to age classification (table S5, figure S5).

#### S1.6.4. Leave-one-cluster-out analysis

$$IRR = \frac{\sum_g D_{1g} / \sum_g T_{1g}}{\sum_g D_{0g} / \sum_g T_{0g}}$$

$$IRR_{(-c)} = \frac{\sum_{g \neq c} D_{1g} / \sum_{g \neq c} T_{1g}}{\sum_{g \neq c} D_{0g} / \sum_{g \neq c} T_{0g}}$$

$$IRR_{\min} = \min_c IRR_{(-c)}, \qquad IRR_{\max} = \max_c IRR_{(-c)}$$

$$\Delta_c = IRR_{(-c)} - IRR$$

Direction stability was assessed relative to one. Zero ratios after removing all comparison-group deaths were treated as sparse-event consequences, not finite log-linear coefficients. Ranges are not confidence intervals (table S11, figure S6).

#### S1.6.5. Adult thresholds and adjustment

Age thresholds of ≥12 and ≥18 years were compared. The former is a descriptive sensitivity threshold and includes adolescents; ≥18 is the primary adult definition.

$$IRR_{IDP}^{(a)} = \frac{D_{IDP,a}/T_{IDP,a}}{D_{host,a}/T_{host,a}}$$

Unadjusted, sex-adjusted, age- and sex-adjusted and age-, sex- and residence-adjusted models were compared; changes in associations do not establish causal mechanisms.

##### S1.6.6. Statistical inference

Conventional and finite-sample-corrected cluster-robust inference were compared. Conditional exact Poisson rate-ratio testing, which does not account for within-cluster dependence, and Bonferroni and Holm corrections across the six principal CMR and U5MR comparisons were additional sensitivity analyses.

$$\alpha_{\mathrm{Bonf}} = \frac{0.05}{6} = 0.00833$$

$$p_k^{\mathrm{adj}} = \min(1,6p_k)$$

The multiplicity corrections were illustrative rather than prespecified. The six comparisons are reported in table S11D.

##### S1.6.7. Exposure error

$$T_g^* = (1 + \delta_g)T_g$$

$$MR_g^* = \frac{MR_g}{1 + \delta_g}$$

$$IRR^* = IRR\,\frac{1 + \delta_0}{1 + \delta_1}$$

The proportional changes are hypothetical, not empirically estimated corrections or formal uncertainty bounds.

##### S1.6.8. Missing VA outputs

For observed fraction $f_k$, $N = 167$ outputs and $M = 4$ missing outputs:

$$W_k = Nf_k$$

$$L_k = \frac{Nf_k}{N + M}, \qquad U_k = \frac{Nf_k + M}{N + M}$$

$$CSMF_k^{\mathrm{complete}} \in \left[\frac{167f_k}{171}, \frac{167f_k + 4}{171}\right]$$

Bounds use 167 observed outputs and four eligible live-born deaths without outputs (four archived adolescent inputs with missing outputs). Each missing record contributes zero or full weight to the cause of interest. These are extreme assumptions, not confidence intervals; upper bounds cannot all be attained simultaneously.

##### S1.6.9. Neonatal eligibility sensitivity

Primary analysis retained six investigator-confirmed live-born neonatal deaths and excluded the three confirmed stillbirths. A separate sensitivity analysis excluded the two investigator-confirmed live-born records without affirmative original signs-of-life responses; the remaining four had affirmative signs.

Birth asphyxia accounted for 46.7% in the six-record primary analysis and 45.0% in the four-record sensitivity analysis. Other neonatal causes were sensitive to exclusion (table S11F). The scenario is not a reclassification of the two records or a confidence interval.

##### S1.6.10. COMCAT eligibility

Of 167 eligible live-born outputs, 89 were assigned recognition, accessing care or quality. Extreme missingness assumptions for the four eligible live-born deaths without outputs gave:

$$L_{\mathcal{H}} = \frac{89}{171} = 52.05\%, \qquad U_{\mathcal{H}} = \frac{93}{171} = 54.39\%$$

All three stillbirth outputs were individually identified and excluded before this analysis.

Observed combined fraction = $89/167 \times 100 = 53.29\%$.

Complete-cohort sensitivity range = 89/171 to 93/171 (52.05% to 54.39%).

These extreme scenarios assess missingness sensitivity and do not validate the underlying classifications.

##### S1.6.11. Event-date, neonatal and roster-eligibility sensitivity

The historical original-date analysis restricted the earlier cohort to 152 live-born deaths with originally recorded dates inside the working Gregorian interval. The excluded 21 reports (11 originally out-of-window, 10 missing) contributed 2,743 reconstructed person-days; the historical analysis is preserved rather than relabelled as updated verification. In the revised specification, 19 reports were confirmed eligible; two exact dates remain conditional exposure assumptions. All combinations of both candidate dates and separate or joint inclusion of the two unresolved reports were tested (16 scenarios). Their inclusion uses prior working dates as provisional exposure assumptions, not confirmed dates. A separate hypothetical exclusion of two confirmed live-born neonatal deaths removed 17 corresponding person-days; five hypothetical non-under-five roster duplicates removed 1,825 roster days, retaining deceased exposure. Neither scenario is an additional correction or reclassification.

All-age and under-five numerators and person-time were recomputed with unchanged 21 analytical clusters. The updated scenarios vary only the stated date and eligibility assumptions; estimates are conditional, not identification bounds. The historical original-date restriction is displayed separately. Table S11G reports representative updated scenarios and the neonatal and roster scenarios; table S11H reports every updated date and eligibility combination.

##### S1.7. Sample size and integrated demographic sensitivity

The sample-size approximation converted daily rates to 365-day probabilities: $p = 0.28 \times 365/10{,}000 = 0.01022$ and $d = 0.05 \times 365/10{,}000 = 0.001825$. Population target = $1.96^2 \times p(1-p) \times 2/d^2$; household target = population target/$(0.95 \times 4.2)$, approximately 5,850. This was a planning approximation, not a claim of achieved design-based precision. For hypothetical birth/migration scenarios, subtract $B \times b + M \times m$ from total person-days and $B \times b + M_5 \times m$ from under-five person-days, holding eligible deaths fixed. $B$ denotes hypothetical surviving births; $b$ is assumed days of exposure removed per birth; $M$ and $M_5$ denote the assumed displaced roster members and under-five members subject to migration adjustment; $m$ is days removed per affected member. The combined adjustments are perturbations, not empirical birth or migration corrections. The survey was not specifically powered for individual subgroup comparisons.

#### Section S2. Supplemental results

The reconciled roster contained 27,955 members from 6,390 households. Among 176 mortality-related reports (173 live-born death reports and three stillbirths), 171 live-born deaths met the primary recall-period specification, including 18 under-five and 142 adult deaths. Reconstructed exposure was 10,233,813 total person-days, 1,410,617 under-five person-days and 5,363,041 adult person-days. Corresponding rates were 0.167, 0.128 and 0.265 per 10,000 group-specific person-days.

Southern and North Western zones contributed 12 of 18 recorded under-five deaths. The Southern Zone had the highest estimated CMR and humanitarian U5MR, and Bora (Southern Zone) the highest district rates. Asgede (North Western Zone) had an elevated neonatal ratio (48.8 per 1,000 reported live births; 2/41, 95% CI 5.9 to 176.2). The expanded child roster reduced Asgede’s U5MR from 0.427 to 0.170 while Bora was unchanged. Displacement sites at Mekelle, Selekhlekha and Shire are described separately, not as representative of inaccessible Western Tigray.

The male CMR ratio was 1.68 (cluster-robust 95% CI 1.23–2.28). The rural U5MR ratio was 3.45 (1.01–11.72), with a conditional exact p value of 0.052 and Bonferroni-adjusted p value of 0.286. Adult displaced versus host mortality was 0.371 vs 0.251; age- and sex-adjusted IRR 1.327 (0.836–2.105).

All 175 archived inputs were linked by confirmed order. Of 171 primary eligible live-born deaths, 167 had outputs; six were completely indeterminate and residual indeterminate probability represented 14.3%. Recognition, accessing care and perceived quality accounted for 89 of 167 assignments (53.3%). All six neonatal deaths had outputs, separately from three stillbirth outputs.

The prior age-informed correction to two implausible birth dates added 352 person-days. Hypothetical birth/migration scenarios yielded CMRs of 0.167 to 0.181 and U5MRs of 0.128 to 0.151. Male-to-female CMR and rural-to-urban U5MR IRRs remained above one after individual cluster exclusions (1.55–1.78 and 2.73–4.79). Illustrative Bonferroni correction retained statistical support for male CMR (adjusted $p=0.014$) but not rural U5MR (adjusted $p=0.286$; conditional exact Poisson $p=0.052$). Age- and sex-adjusted displacement IRRs ranged from 1.020 to 1.460 under cluster exclusions; the primary adjusted interval included one. Birth asphyxia was 46.7% in six linked live-born neonatal deaths and 45.0% after hypothetically excluding two records; extreme missing-output assumptions yielded grouped COMCAT proportions of 52.0% to 54.4%. These are scenario-dependent ranges, not confidence intervals. See tables S11A–H and figures S5–S6.

The historical restriction to originally in-window dates yielded a CMR of 0.149 (95% CI 0.120 to 0.185); U5MR was unchanged. Across updated alternative date choices and inclusion of either or both unresolved records, CMR ranged from 0.167 to 0.169 and 171–173 deaths were included. Hypothetical exclusion of two investigator-confirmed neonatal deaths reduced U5MR to 0.113 (95% CI 0.057 to 0.228); removing five potential roster duplicates had negligible effects. The two unresolved date-eligibility reports were excluded from the primary analysis; the two neonatal records remained eligible.

#### Section S3. Supplemental tables

##### Table S1. Population and mortality event reconciliation

| Analytical component | Records |
| --- | --- |
| Participating households | 6,390 |
| Original manuscript population | 27,951 |
| Sum of reported household sizes | 27,953 |
| Reconciled individual roster | 27,955 |
| Households with exact roster agreement | 6,359 |
| Households with roster discrepancies | 31 |
| Households reporting mortality events (before final adjudication) | 170 |
| Total mortality-related events | 176 |
| Live-born death reports before final adjudication | 173 |
| Stillbirths | 3 |
| Live births | 818 |
| Under-five deaths | 18 |
| Primary eligible adult deaths (≥18 years) | 142 |
| InterVA inputs | 175 |
| InterVA outputs | 171 |
| Inputs without corresponding outputs | 4 |
| Primary eligible live-born deaths | 171 |
| Live-born reports excluded: unresolved recall eligibility | 2 |

##### Table S2. Full respondent characteristics

| Characteristics | Frequency | Percentage |
| --- | --- | --- |
| **Marital status** | | |
| Single | 334 | 5.2 |

| Characteristics | Frequency | Percentage |
| --- | --- | --- |
| Married | 4,189 | 65.6 |
| Widowed | 872 | 13.6 |
| Divorced | 773 | 12.1 |
| Separated | 222 | 3.5 |
| **Education** | | |
| No formal education | 2,912 | 45.6 |
| Able to read and write | 292 | 4.6 |
| Elementary education | 1,558 | 24.4 |
| Secondary education | 1,193 | 18.7 |
| College and above | 435 | 6.8 |
| **Occupation** | | |
| Homemaker | 1,161 | 18.2 |
| Unemployed | 1,053 | 16.5 |
| Farming | 2,624 | 41.1 |
| Private business | 744 | 11.6 |
| Government employee | 272 | 4.3 |
| Private-sector employee | 200 | 3.1 |
| Other | 336 | 5.3 |
| **Religion** | | |
| Orthodox Christian | 6,233 | 97.5 |
| Muslim | 70 | 1.1 |
| Catholic | 82 | 1.3 |
| Protestant | 1 | 0.02 |
| Other | 4 | 0.06 |
| **Ethnicity** | | |
| Tigrayan | 6,282 | 98.3 |
| Amhara | 6 | 0.09 |
| Irob | 100 | 1.6 |
| Other | 2 | 0.03 |

Denominator: 6,390 respondents. Education categories, including the 435 college-and-above respondents, were reconciled against the original household exports; counts sum to 6,390.

#### Table S3. Mortality-related events by age and sex

| Age at death | Female | Male | Total |
| --- | --- | --- | --- |
| Neonatal | 3 | 3 | 6 |
| Post-neonatal | 2 | 4 | 6 |
| 1–4 years | 2 | 4 | 6 |
| 5–11 years | 1 | 1 | 2 |
| 12–17 years | 3 | 6 | 9 |
| ≥18 years | 55 | 87 | 142 |
| Eligible live-born deaths | 66 | 105 | 171 |
| Stillbirths | 2 | 1 | 3 |
| Primary eligible deaths and stillbirths | 68 | 106 | 174 |

Stillbirths are excluded from live-born mortality numerators.

#### Table S4. Geographical mortality estimates

| Surveyed setting | Deaths | CMR (95% CI) | Under-five deaths | U5MR (95% CI) |
| --- | --- | --- | --- | --- |

| Surveyed setting | Deaths | CMR (95% CI) | Under-five deaths | U5MR (95% CI) |
| --- | --- | --- | --- | --- |
| Central | 16 | 0.110 (0.063–0.178) | 1 | 0.042 (0.001–0.234) |
| Eastern | 28 | 0.204 (0.136–0.295) | 2 | 0.132 (0.016–0.477) |
| Mekelle | 23 | 0.134 (0.085–0.201) | 1 | 0.043 (0.001–0.241) |
| North Western | 28 | 0.178 (0.118–0.257) | 6 | 0.270 (0.099–0.588) |
| Southern | 30 | 0.268 (0.181–0.382) | 6 | 0.344 (0.126–0.750) |
| South Eastern | 22 | 0.121 (0.076–0.183) | 2 | 0.072 (0.009–0.261) |
| Displacement sites | 24 | 0.205 (0.131–0.304) | 0 | 0.000 (0.000–0.315) |

Exact Poisson 95% CIs per 10,000 corresponding person-days. Displacement sites are not geographically representative of Western Tigray.

#### Table S5. District/site mortality estimates and under-five classification sensitivity

| District/site | Deaths | CMR (95% CI) | Under-five deaths | U5MR (95% CI) | Expanded U5MR |
| --- | --- | --- | --- | --- | --- |
| Abergele Yechila | 6 | 0.113 (0.041–0.246) | 0 | 0.000 (0.000–0.438) | 0.000 |
| Adigudom | 2 | 0.033 (0.004–0.120) | 0 | 0.000 (0.000–0.409) | 0.000 |
| Alamata | 10 | 0.227 (0.109–0.417) | 1 | 0.137 (0.003–0.766) | 0.083 |
| Asgede | 13 | 0.185 (0.098–0.316) | 4 | 0.427 (0.116–1.092) | 0.170 |
| Ayder | 6 | 0.170 (0.062–0.371) | 1 | 0.228 (0.006–1.271) | 0.228 |
| Bizet | 10 | 0.246 (0.118–0.452) | 0 | 0.000 (0.000–1.042) | 0.000 |
| Bora | 14 | 0.370 (0.202–0.620) | 4 | 0.662 (0.180–1.696) | 0.662 |
| Egela | 4 | 0.080 (0.022–0.206) | 0 | 0.000 (0.000–0.481) | 0.000 |
| Erob | 3 | 0.196 (0.040–0.573) | 0 | 0.000 (0.000–2.063) | 0.000 |
| Hadnet | 9 | 0.108 (0.049–0.205) | 0 | 0.000 (0.000–0.311) | 0.000 |
| Hawzen | 15 | 0.185 (0.104–0.305) | 2 | 0.204 (0.025–0.737) | 0.204 |
| Kola Tembien | 6 | 0.140 (0.051–0.304) | 1 | 0.129 (0.003–0.720) | 0.129 |
| Laelay Koraro | 8 | 0.228 (0.099–0.450) | 1 | 0.221 (0.006–1.229) | 0.221 |
| Mekelle IDP site | 12 | 0.247 (0.128–0.431) | 0 | 0.000 (0.000–0.669) | 0.000 |
| Neksege | 6 | 0.199 (0.073–0.433) | 1 | 0.244 (0.006–1.357) | 0.241 |
| Quiha | 8 | 0.151 (0.065–0.297) | 0 | 0.000 (0.000–0.538) | 0.000 |
| Selekhlekha IDP site | 6 | 0.205 (0.075–0.446) | 0 | 0.000 (0.000–1.944) | 0.000 |
| Samre | 10 | 0.125 (0.060–0.230) | 1 | 0.084 (0.002–0.470) | 0.084 |
| Seharti | 10 | 0.241 (0.116–0.443) | 1 | 0.147 (0.004–0.821) | 0.147 |
| Shire Endasilasie | 7 | 0.134 (0.054–0.276) | 1 | 0.121 (0.003–0.672) | 0.121 |
| Shire IDP site | 6 | 0.152 (0.056–0.331) | 0 | 0.000 (0.000–0.856) | 0.000 |

Primary exact Poisson estimates; expanded under-five rates retained from the prior district sensitivity table. District/site labels follow the investigator-approved geographical crosswalk; Bora is in the Southern Zone and Asgede in the North Western Zone.

#### Table S6. Mortality rates by sex, residence and displacement status

| Group | CMR deaths | CMR (95% CI) | Under-five deaths | U5MR (95% CI) |
| --- | --- | --- | --- | --- |
| Female | 66 | 0.126 (0.097–0.160) | 7 | 0.106 (0.043–0.219) |
| Male | 105 | 0.211 (0.172–0.255) | 11 | 0.147 (0.073–0.262) |
| Host | 145 | 0.163 (0.138–0.192) | 17 | 0.135 (0.078–0.215) |
| IDP | 26 | 0.195 (0.127–0.285) | 1 | 0.068 (0.002–0.379) |
| Rural | 115 | 0.189 (0.156–0.226) | 15 | 0.180 (0.101–0.296) |
| Urban | 56 | 0.135 (0.102–0.176) | 3 | 0.052 (0.011–0.152) |

Exact Poisson 95% CIs, conditional on reconstructed person-days.

#### Table S7. Mortality by displacement status and age threshold

| Age threshold | Community | Population | Deaths | Rate (95% CI) |
| --- | --- | --- | --- | --- |
| ≥12 years | Host | 16,357 | 127 | 0.212 (0.177–0.252) |
| ≥12 years | IDP | 2,451 | 24 | 0.267 (0.171–0.397) |
| ≥18 years | Host | 12,933 | 119 | 0.251 (0.208–0.300) |
| ≥18 years | IDP | 1,689 | 23 | 0.371 (0.235–0.556) |

≥12 includes adolescents and is a descriptive sensitivity specification; ≥18 is primary. Rates per 10,000 age-group person-days; exact Poisson 95% CIs. Reconstructed person-days (host, IDP): age ≥12, 5,993,483 and 899,040; age ≥18, 4,742,326 and 620,715.

#### Table S8A. Verbal autopsy linkage, eligibility and uncertainty

| Indicator | Number | Percentage |
| --- | --- | --- |
| All reconciled survey events | 176 | 100.0 |
| Original VA repeat-module records linked | 175 | 100.0 of 175 |
| Archive VA inputs | 175 | 100.0 |
| All available model outputs | 171 | 97.7 of 175 |
| Missing archived outputs | 4 | 2.3 of 175 |
| Primary eligible live-born deaths | 171 | 100.0 |
| Eligible deaths with VA inputs | 171 | 100.0 of 171 |
| Eligible deaths with available outputs | 167 | 97.7 of 171 |
| Eligible deaths without outputs | 4 | 2.3 of 171 |
| Stillbirths with outputs (excluded) | 3 | 100.0 of 3 |
| Completely indeterminate (eligible outputs) | 6 | 3.6 of 167 |
| Residual indeterminate probability | NA | 14.3 |
| Output from unresolved report (excluded) | 1 | NA |

Table S8B. Individual linkage and available outputs by reconciled survey age at death

| Reconciled survey age/status | Survey events | Linked VA inputs | Available outputs |
| --- | --- | --- | --- |
| Neonatal (live-born) | 6 | 6 | 6 |
| Postneonatal | 6 | 6 | 6 |
| 1–4 years | 6 | 6 | 6 |
| 5–11 years | 2 | 2 | 2 |
| 12–17 years | 9 | 9 | 5 |
| ≥18 years | 142 | 142 | 142 |
| Stillbirths | 3 | 3 | 3 |
| Primary eligible and stillbirth totals | 174 | 174 | 170 |

#### Table S9A. Adults aged ≥18 years (n=142)

| Probable cause | First-ranked n | First-ranked % | Weighted % |
| --- | --- | --- | --- |
| Indeterminate | 5 | 3.52 | 14.88 |
| Other and unspecified cardiac disease | 18 | 12.68 | 10.77 |
| Pulmonary tuberculosis | 12 | 8.45 | 7.70 |
| HIV/AIDS-related death | 12 | 8.45 | 7.56 |
| Renal failure | 9 | 6.34 | 6.23 |
| Severe malnutrition | 7 | 4.93 | 4.74 |
| Reproductive neoplasms | 6 | 4.23 | 4.13 |
| Digestive neoplasms | 6 | 4.23 | 4.11 |

| Probable cause | First-ranked n | First-ranked % | Weighted % |
| --- | --- | --- | --- |
| Acute cardiac disease | 6 | 4.23 | 3.78 |
| Assault | 9 | 6.34 | 3.76 |
| Acute respiratory infections incl. pneumonia | 5 | 3.52 | 3.50 |
| Diabetes mellitus | 5 | 3.52 | 3.31 |
| Stroke | 5 | 3.52 | 3.10 |
| Intentional self-harm | 4 | 2.82 | 2.59 |
| Respiratory neoplasms | 4 | 2.82 | 2.42 |
| Liver cirrhosis | 3 | 2.11 | 1.91 |
| Chronic obstructive pulmonary disease | 2 | 1.41 | 1.61 |
| Exposure to force of nature | 2 | 1.41 | 1.48 |
| Other and unspecified neoplasms | 3 | 2.11 | 1.45 |
| Accidental falls | 2 | 1.41 | 1.39 |
| Road traffic injuries | 3 | 2.11 | 1.39 |
| Other and unspecified noncommunicable diseases | 2 | 1.41 | 1.30 |
| Diarrhoeal diseases | 2 | 1.41 | 1.13 |
| Accidental exposure to smoke, fire and flames | 2 | 1.41 | 1.05 |
| Non-obstetric sepsis | 2 | 1.41 | 1.03 |
| Breast neoplasms | 2 | 1.41 | 0.78 |
| Obstetric haemorrhage | 1 | 0.70 | 0.70 |
| Other and unspecified infectious diseases | 1 | 0.70 | 0.70 |
| Other and unspecified external causes | 1 | 0.70 | 0.66 |
| Accidental drowning and submersion | 1 | 0.70 | 0.35 |
| Meningitis and encephalitis | 0 | 0.00 | 0.25 |
| Acute abdomen | 0 | 0.00 | 0.23 |
| Total | 142 | 100.00 | 100.00 |

Linked live-born adult deaths with available outputs. Remaining uncertainty reflects probabilistic assignments and incomplete preprocessing documentation.

#### Table S9B. Non-neonatal children and adolescents aged 28 days–17 years (n=19)

| Probable cause | First-ranked n | First-ranked % | Weighted % |
| --- | --- | --- | --- |
| Meningitis and encephalitis | 6 | 31.58 | 31.42 |
| HIV/AIDS-related death | 2 | 10.53 | 12.26 |
| Diarrhoeal diseases | 2 | 10.53 | 9.95 |
| Acute cardiac disease | 2 | 10.53 | 8.42 |
| Indeterminate | 0 | 0.00 | 8.00 |
| Exposure to force of nature | 1 | 5.26 | 7.53 |
| Acute abdomen | 1 | 5.26 | 5.16 |
| Intentional self-harm | 1 | 5.26 | 4.11 |
| Other and unspecified noncommunicable diseases | 1 | 5.26 | 3.42 |
| Accidental falls | 1 | 5.26 | 3.16 |
| Road traffic injuries | 1 | 5.26 | 2.84 |
| Liver cirrhosis | 1 | 5.26 | 2.37 |

| Probable cause | First-ranked n | First-ranked % | Weighted % |
| --- | --- | --- | --- |
| Assault | 0 | 0.00 | 1.37 |
| Total | 19 | 100.00 | 100.00 |

Linked live-born non-neonatal deaths below age 18 with available outputs. Four adolescent deaths have no output.

#### Table S9C. Live-born neonatal deaths (n=6)

| Probable cause | First-ranked n | First-ranked % | Weighted % |
| --- | --- | --- | --- |
| Birth asphyxia | 3 | 50.00 | 46.67 |
| Indeterminate | 1 | 16.67 | 21.83 |
| Congenital malformation | 1 | 16.67 | 16.67 |
| Neonatal pneumonia | 1 | 16.67 | 14.83 |
| Total | 6 | 100.00 | 100.00 |

Six investigator-confirmed live-born neonatal deaths with available outputs; three stillbirths excluded. Very small event count limits interpretation.

#### Table S9D. All linked live-born deaths with outputs (n=167)

| Probable cause | First-ranked n | First-ranked % | Weighted % |
| --- | --- | --- | --- |
| Indeterminate | 6 | 3.59 | 14.35 |
| Other and unspecified cardiac disease | 18 | 10.78 | 9.16 |
| HIV/AIDS-related death | 14 | 8.38 | 7.83 |
| Pulmonary tuberculosis | 12 | 7.19 | 6.55 |
| Renal failure | 9 | 5.39 | 5.30 |
| Acute cardiac disease | 8 | 4.79 | 4.17 |
| Severe malnutrition | 7 | 4.19 | 4.03 |
| Meningitis and encephalitis | 6 | 3.59 | 3.78 |
| Reproductive neoplasms | 6 | 3.59 | 3.51 |
| Digestive neoplasms | 6 | 3.59 | 3.49 |
| Assault | 9 | 5.39 | 3.35 |
| Acute respiratory infections incl. pneumonia | 5 | 2.99 | 2.98 |
| Diabetes mellitus | 5 | 2.99 | 2.81 |
| Intentional self-harm | 5 | 2.99 | 2.67 |
| Stroke | 5 | 2.99 | 2.63 |
| Exposure to force of nature | 3 | 1.80 | 2.11 |
| Diarrhoeal diseases | 4 | 2.40 | 2.09 |
| Respiratory neoplasms | 4 | 2.40 | 2.05 |
| Liver cirrhosis | 4 | 2.40 | 1.89 |
| Birth asphyxia | 3 | 1.80 | 1.68 |
| Accidental falls | 3 | 1.80 | 1.54 |
| Road traffic injuries | 4 | 2.40 | 1.50 |
| Other and unspecified noncommunicable diseases | 3 | 1.80 | 1.50 |
| Chronic obstructive pulmonary disease | 2 | 1.20 | 1.37 |
| Other and unspecified neoplasms | 3 | 1.80 | 1.23 |
| Accidental exposure to smoke, fire and flames | 2 | 1.20 | 0.89 |
| Non-obstetric sepsis | 2 | 1.20 | 0.87 |
| Acute abdomen | 1 | 0.60 | 0.78 |
| Breast neoplasms | 2 | 1.20 | 0.66 |

| Probable cause | First-ranked n | First-ranked % | Weighted % |
| --- | --- | --- | --- |
| Obstetric haemorrhage | 1 | 0.60 | 0.60 |
| Congenital malformation | 1 | 0.60 | 0.60 |
| Other and unspecified infectious diseases | 1 | 0.60 | 0.60 |
| Other and unspecified external causes | 1 | 0.60 | 0.56 |
| Neonatal pneumonia | 1 | 0.60 | 0.53 |
| Accidental drowning and submersion | 1 | 0.60 | 0.29 |
| Total | 167 | 100.00 | 100.00 |

Stillbirths excluded. Percentages use all 167 eligible live-born deaths with available model outputs, including fully indeterminate outputs.

#### Table S9E. Under-five deaths with available outputs (n=18)

| Probable cause | First-ranked n | First-ranked % | Weighted % |
| --- | --- | --- | --- |
| Meningitis and encephalitis | 5 | 27.78 | 27.78 |
| Birth asphyxia | 3 | 16.67 | 15.56 |
| HIV/AIDS-related death | 2 | 11.11 | 12.94 |
| Diarrhoeal diseases | 2 | 11.11 | 10.50 |
| Indeterminate | 1 | 5.56 | 9.89 |
| Congenital malformation | 1 | 5.56 | 5.56 |
| Acute abdomen | 1 | 5.56 | 5.44 |
| Neonatal pneumonia | 1 | 5.56 | 4.94 |
| Acute cardiac disease | 1 | 5.56 | 4.89 |
| Liver cirrhosis | 1 | 5.56 | 2.50 |
| Total | 18 | 100.00 | 100.00 |

All 18 recorded under-five deaths had linked outputs. Sparse event counts warrant descriptive interpretation.

#### Table S10. Circumstances surrounding live-born deaths by survey sex

| COMCAT category | Female (n=65) | Male (n=102) | Overall (n=167) |
| --- | --- | --- | --- |
| Illness recognition | 23 (35.4%) | 23 (22.5%) | 46 (27.5%) |
| Accessing care | 16 (24.6%) | 18 (17.6%) | 34 (20.4%) |
| Inevitability | 10 (15.4%) | 21 (20.6%) | 31 (18.6%) |
| Traditions | 5 (7.7%) | 12 (11.8%) | 17 (10.2%) |
| Emergencies | 4 (6.2%) | 12 (11.8%) | 16 (9.6%) |
| Multiple | 4 (6.2%) | 10 (9.8%) | 14 (8.4%) |
| Perceived quality of care | 3 (4.6%) | 6 (5.9%) | 9 (5.4%) |
| Combined recognition, accessing and quality | 42 (64.6%) | 47 (46.1%) | 89 (53.3%) |
| Total | 65 | 102 | 167 |

Assignments are algorithm-derived. The exploratory aggregation is not a separate COMCAT category or measure of preventability.

#### Table S11. Sensitivity and robustness analyses

#### S11A. Exposure approximations and alternative child classifications

| Specification | CMR | U5MR |
| --- | --- | --- |
| Historical earlier date-informed exposure (173 deaths, 10,233,034 days) | 0.169060 | 0.127604 |
| Updated primary exposure (171 deaths, 10,233,813 days) | 0.167093 | 0.127604 |
| Midpoint approximation (171 deaths) | 0.167077 | 0.127495 |
| Expanded under-five roster (4,412) | Not affected | 0.112 |

Rates per 10,000 corresponding person-days. Midpoint results recalculate a half-period approximation for eligible deaths.

#### S11B. Joint birth and migration exposure perturbations

| Scenario | CMR | U5MR |
| --- | --- | --- |
| Primary | 0.167 | 0.128 |
| Full hypothetical scenario range | 0.167–0.181 | 0.128–0.151 |
| 818 hypothetical births; midpoint adjustment; 90 days removed per displaced member | 0.175 | 0.147 |

Not empirically estimated corrections or confidence intervals.

#### S11C. Absolute leave-one-cluster-out rates

| Indicator | Primary rate | Range |
| --- | --- | --- |
| CMR | 0.167 | 0.159–0.175 |
| U5MR | 0.128 | 0.104–0.139 |
| Adult | 0.265 | 0.255–0.279 |

#### S11D. Multiple-comparison and alternative inference sensitivity

| Comparison | IRR (robust 95% CI) | Robust p | Conventional p | Exact p | Bonferroni p | Holm p |
| --- | --- | --- | --- | --- | --- | --- |
| CMR Male vs Female | 1.68 (1.23–2.28) | 0.002 | 0.001 | 0.001 | 0.014 | 0.014 |
| CMR Rural vs Urban | 1.39 (0.93–2.09) | 0.101 | 0.041 | 0.043 | 0.604 | 0.402 |
| CMR IDP vs Host | 1.19 (0.84–1.69) | 0.299 | 0.405 | 0.426 | 1.000 | 0.896 |
| U5MR Male vs Female | 1.38 (0.60–3.17) | 0.426 | 0.503 | 0.638 | 1.000 | 0.896 |
| U5MR Rural vs Urban | 3.45 (1.01–11.72) | 0.048 | 0.050 | 0.052 | 0.286 | 0.238 |
| U5MR IDP vs Host | 0.51 (0.04–6.05) | 0.572 | 0.507 | 1.000 | 1.000 | 0.896 |

Conventional and exact Poisson methods do not account for clustering. Adjustments use six robust p values.

#### S11D.1. Conditional exact Poisson rate-ratio sensitivity

| Comparison | IRR (exact 95% CI) | Exact p |
| --- | --- | --- |
| CMR Male vs Female | 1.676 (1.220–2.316) | 0.001 |
| CMR Rural vs Urban | 1.394 (1.005–1.955) | 0.043 |
| CMR IDP vs Host | 1.194 (0.755–1.821) | 0.426 |
| U5MR Male vs Female | 1.382 (0.489–4.205) | 0.638 |
| U5MR Rural vs Urban | 3.449 (0.976–18.585) | 0.052 |
| U5MR IDP vs Host | 0.505 (0.012–3.223) | 1.000 |

Conditional exact inference ignores within-cluster dependence.

#### S11E. Rate-ratio and adult model leave-one-cluster-out sensitivity

| Comparison | IRR (robust 95% CI) | p | Leave-one-out range |
| --- | --- | --- | --- |
| CMR Male vs Female | 1.676 (1.231–2.280) | 0.002 | 1.551–1.777 |
| CMR Rural vs Urban | 1.394 (0.932–2.086) | 0.101 | 1.237–1.566 |
| CMR IDP vs Host | 1.194 (0.844–1.688) | 0.299 | 1.010–1.299 |
| U5MR Male vs Female | 1.382 (0.602–3.170) | 0.426 | 1.139–1.613 |
| U5MR Rural vs Urban | 3.449 (1.015–11.722) | 0.048 | 2.726–4.790 |
| U5MR IDP vs Host | 0.505 (0.042–6.049) | 0.572 | 0.000–0.807 |
| Adult IDP vs host: Unadjusted | 1.477 (1.008–2.164) | 0.046 | 1.213–1.599 |
| Adult IDP vs host: Sex-adjusted | 1.509 (1.027–2.217) | 0.037 | 1.241–1.650 |
| Adult IDP vs host: Age- and sex-adjusted | 1.327 (0.836–2.105) | 0.216 | 1.020–1.460 |
| Adult IDP vs host: Age, sex and residence-adjusted | 1.379 (0.839–2.267) | 0.193 | 1.034–1.602 |

#### S11F. Verbal autopsy eligibility and missing-output sensitivity

| Analysis | Sensitivity value/range |
| --- | --- |
| Birth asphyxia (neonatal: primary six vs sensitivity four) | 46.7% vs 45.0% |

| Analysis | Sensitivity value/range |
| --- | --- |
| Congenital malformation (neonatal: primary six vs sensitivity four) | 16.7% vs 0.0% |
| Neonatal pneumonia (neonatal: primary six vs sensitivity four) | 14.8% vs 22.3% |
| Indeterminate (neonatal: primary six vs sensitivity four) | 21.8% vs 32.8% |
| Other and unspecified cardiac disease (four unavailable eligible live-born outputs) | 8.95% to 11.29% |
| HIV/AIDS-related death (four unavailable eligible live-born outputs) | 7.64% to 9.98% |
| Pulmonary tuberculosis (four unavailable eligible live-born outputs) | 6.40% to 8.74% |
| Indeterminate (four unavailable eligible live-born outputs) | 14.01% to 16.35% |
| Combined recognition, accessing and quality (four unavailable eligible outputs) | 52.05% to 54.39% |

The six-record primary and four-record sensitivity neonatal analyses use linked live-born records. Extreme missingness ranges use all 171 eligible live-born deaths and are not confidence intervals; cause-specific upper bounds cannot all occur simultaneously.

#### S11G. Event-date, neonatal and roster-eligibility sensitivity

| Scenario | Deaths | Person-days | CMR (95% CI) | U5 deaths | U5 person-days | U5MR (95% CI) |
| --- | --- | --- | --- | --- | --- | --- |
| Updated primary; unresolved reports excluded | 171 | 10,233,813 | 0.167 (0.137–0.203) | 18 | 1,410,617 | 0.128 (0.069–0.237) |
| Historical original in-window dates only | 152 | 10,230,643 | 0.149 (0.120–0.185) | 18 | 1,410,617 | 0.128 (0.069–0.237) |
| Hypothetical two live-born neonatal exclusions | 169 | 10,233,796 | 0.165 (0.136–0.200) | 16 | 1,410,600 | 0.113 (0.057–0.228) |
| Hypothetical five roster duplicates | 171 | 10,231,988 | 0.167 (0.137–0.203) | 18 | 1,410,617 | 0.128 (0.069–0.237) |
| Updated: include child report only | 172 | 10,234,078 | 0.168 (0.139–0.204) | 18 | 1,410,617 | 0.128 (0.069–0.237) |
| Updated: include adult report only | 172 | 10,233,865 | 0.168 (0.138–0.205) | 18 | 1,410,617 | 0.128 (0.069–0.237) |
| Updated: include both reports | 173 | 10,234,130 | 0.169 (0.139–0.205) | 18 | 1,410,617 | 0.128 (0.069–0.237) |
| Historical 173-death specification | 173 | 10,233,386 | 0.169 (0.139–0.205) | 18 | 1,410,617 | 0.128 (0.069–0.237) |

Rates per 10,000 corresponding person-days, with 95% cluster-aware confidence intervals. Scenarios are separate hypothetical eligibility perturbations; historical estimates are labelled explicitly. Exact Poisson intervals and unrounded calculation outputs are retained in the aggregate analytical files. The original-date restriction retains reconstructed exposure for included events

#### S11H. Updated date and eligibility sensitivity combinations

| Earlier/later candidate dates* | Unresolved reports included | Deaths | Person-days | CMR (95% CI) |
| --- | --- | --- | --- | --- |
| D/D | Neither | 171 | 10,233,574 | 0.167 (0.137–0.203) |
| D/D | Adult only | 172 | 10,233,626 | 0.168 (0.138–0.205) |
| D/D | Child only | 172 | 10,233,839 | 0.168 (0.139–0.204) |
| D/D | Both | 173 | 10,233,891 | 0.169 (0.139–0.205) |
| D/E | Neither | 171 | 10,233,663 | 0.167 (0.137–0.203) |
| D/E | Adult only | 172 | 10,233,715 | 0.168 (0.138–0.205) |
| D/E | Child only | 172 | 10,233,928 | 0.168 (0.139–0.204) |
| D/E | Both | 173 | 10,233,980 | 0.169 (0.139–0.205) |
| E/D | Neither | 171 | 10,233,724 | 0.167 (0.137–0.203) |
| E/D | Adult only | 172 | 10,233,776 | 0.168 (0.138–0.205) |
| E/D | Child only | 172 | 10,233,989 | 0.168 (0.139–0.204) |
| E/D | Both | 173 | 10,234,041 | 0.169 (0.139–0.205) |
| E/E | Neither | 171 | 10,233,813 | 0.167 (0.137–0.203) |
| E/E | Adult only | 172 | 10,233,865 | 0.168 (0.138–0.205) |
| E/E | Child only | 172 | 10,234,078 | 0.168 (0.139–0.204) |
| E/E | Both | 173 | 10,234,130 | 0.169 (0.139–0.205) |

* D and E denote alternative candidate dates for the two confirmed eligible deaths with date uncertainty; E/E is the approved conditional exposure specification. Included unresolved reports use earlier working dates provisionally. Cluster-aware CIs, not scenario bounds.

#### Table S12. Adult exposure by age, sex and community

| Community | Age | Sex | Roster | Deaths | Person-days |
| --- | --- | --- | --- | --- | --- |
| Host | 18–49 | Female | 5,401 | 9 | 1,972,902 |
| Host | 18–49 | Male | 4,529 | 29 | 1,658,528 |
| Host | 50–64 | Female | 939 | 10 | 344,219 |
| Host | 50–64 | Male | 856 | 7 | 313,186 |

| Community | Age | Sex | Roster | Deaths | Person-days |
|---|---|---|---|---|---|
| Host | 65+ | Female | 592 | 25 | 221,201 |
| Host | 65+ | Male | 616 | 39 | 232,290 |
| IDP | 18–49 | Female | 772 | 4 | 282,393 |
| IDP | 18–49 | Male | 531 | 3 | 194,158 |
| IDP | 50–64 | Female | 104 | 2 | 38,138 |
| IDP | 50–64 | Male | 84 | 2 | 30,908 |
| IDP | 65+ | Female | 88 | 5 | 33,341 |
| IDP | 65+ | Male | 110 | 7 | 41,777 |

#### Table S13. Adult age distribution and mortality

| Community | Age | Roster | Deaths | Rate (95% CI) |
|---|---|---|---|---|
| Host | 18–49 | 9,930 | 38 | 0.105 (0.074–0.144) |
| Host | 50–64 | 1,795 | 17 | 0.259 (0.151–0.414) |
| Host | 65+ | 1,208 | 64 | 1.411 (1.087–1.802) |
| IDP | 18–49 | 1,303 | 7 | 0.147 (0.059–0.303) |
| IDP | 50–64 | 188 | 4 | 0.579 (0.158–1.483) |
| IDP | 65+ | 198 | 12 | 1.597 (0.825–2.790) |

Exact Poisson 95% CIs per 10,000 corresponding person-days; age transitions and migration not reconstructed.

#### Table S14. Reconstructed exposure denominators for tables S4–S6

| Group | Deaths | Person-days | Under-five deaths | Under-five person-days |
|---|---|---|---|---|
| Zone: Central | 16 | 1,457,445 | 1 | 238,344 |
| Zone: Eastern | 28 | 1,370,194 | 2 | 151,315 |
| Zone: Mekelle | 23 | 1,718,360 | 1 | 231,072 |
| Zone: North Western | 28 | 1,575,845 | 6 | 221,992 |
| Zone: Southern | 30 | 1,121,229 | 6 | 174,216 |
| Zone: South Eastern | 22 | 1,817,594 | 2 | 276,513 |
| Setting: Displacement sites | 24 | 1,173,146 | 0 | 117,165 |
| District/site: Abergele Yechila | 6 | 530,808 | 0 | 84,315 |
| District/site: Adigudom | 2 | 604,088 | 0 | 90,155 |
| District/site: Alamata | 10 | 440,836 | 1 | 72,767 |
| District/site: Asgede | 13 | 703,145 | 4 | 93,778 |
| District/site: Ayder | 6 | 352,455 | 1 | 43,827 |
| District/site: Bizet | 10 | 407,085 | 0 | 35,405 |
| District/site: Bora | 14 | 378,820 | 4 | 60,392 |
| District/site: Egela | 4 | 497,317 | 0 | 76,650 |
| District/site: Erob | 3 | 152,908 | 0 | 17,885 |
| District/site: Hadnet | 9 | 834,510 | 0 | 118,625 |
| District/site: Hawzen | 15 | 810,201 | 2 | 98,025 |
| District/site: Kola Tembien | 6 | 429,320 | 1 | 77,379 |
| District/site: Laelay Koraro | 8 | 350,373 | 1 | 45,319 |
| District/site: Mekelle IDP site | 12 | 486,027 | 0 | 55,115 |
| District/site: Neksege | 6 | 301,573 | 1 | 41,057 |
| District/site: Quiha | 8 | 531,395 | 0 | 68,620 |
| District/site: Samre | 10 | 798,679 | 1 | 118,457 |
| District/site: Seharti | 10 | 414,827 | 1 | 67,901 |
| District/site: Selekhlekha IDP site | 6 | 292,842 | 0 | 18,980 |
| District/site: Shire Endasilasie | 7 | 522,327 | 1 | 82,895 |
| District/site: Shire IDP site | 6 | 394,277 | 0 | 43,070 |
| Sex: Female | 66 | 5,249,533 | 7 | 660,072 |
| Sex: Male | 105 | 4,984,280 | 11 | 750,545 |
| Residence: Rural | 115 | 6,094,971 | 15 | 834,813 |
| Residence: Urban | 56 | 4,138,842 | 3 | 575,804 |
| Displacement: Host | 145 | 8,897,461 | 17 | 1,263,463 |
| Displacement: IDP | 26 | 1,336,352 | 1 | 147,154 |

Each geographical or demographic dimension partitions the same surveyed population. Tables S4–S6 report rates and exact Poisson CIs; denominators here permit their reproduction. IDP status and location in a displacement site are distinct.

### Section S4. Supplemental figures

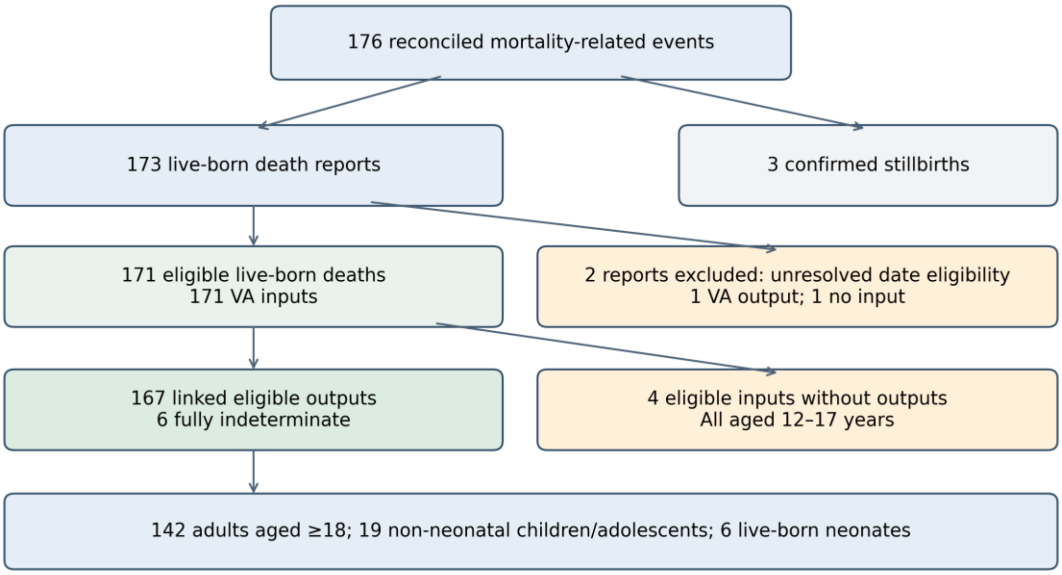



Figure S1. Reconciliation of survey deaths, stillbirths, verbal autopsy inputs and available InterVA-5 outputs using investigator-confirmed individual linkage.

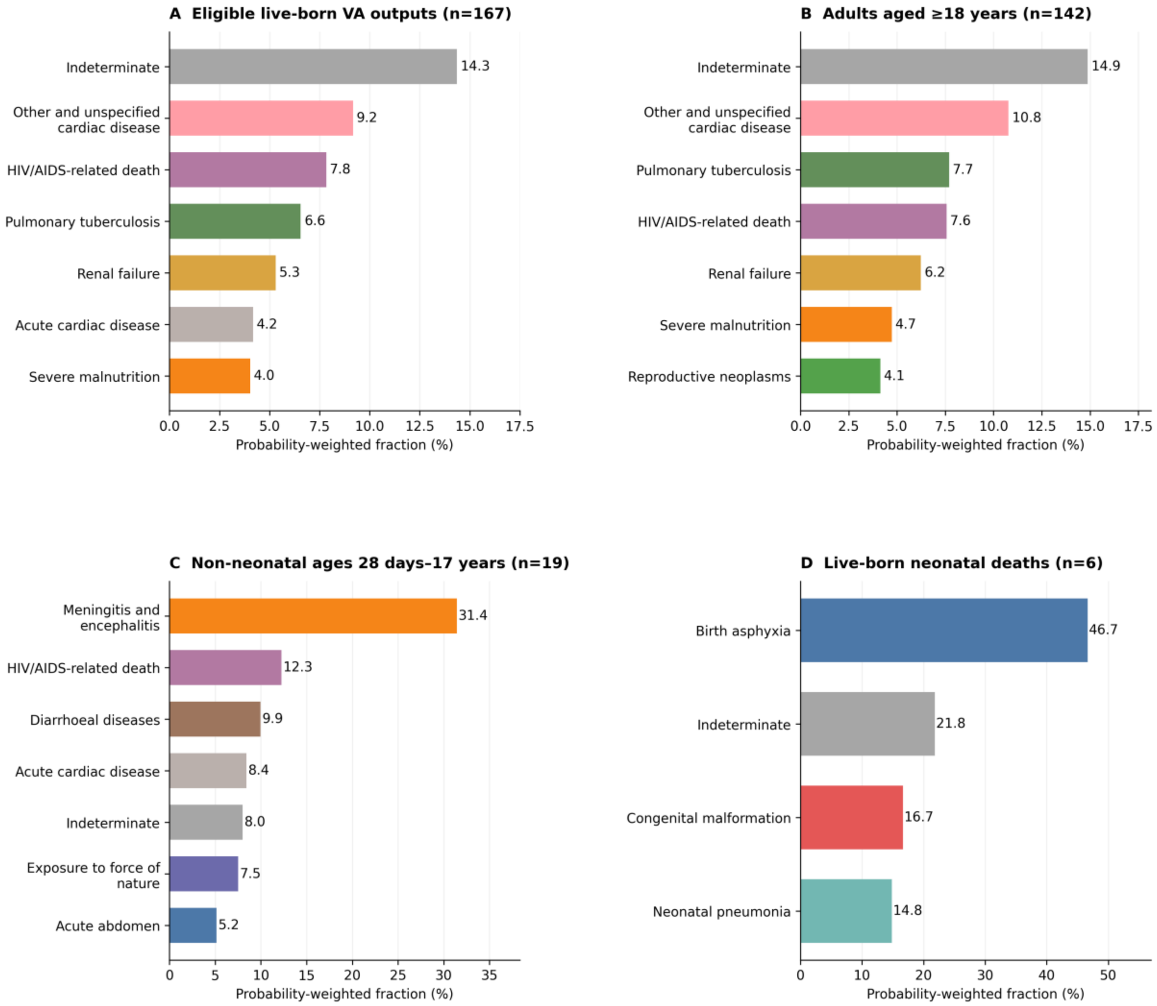



Figure S2. Leading probability-weighted probable causes and indeterminate fractions among 167 eligible live-born deaths with linked VA outputs, overall and by reconciled survey age at death. Complete distributions are in table S9; neonatal estimates are descriptive.

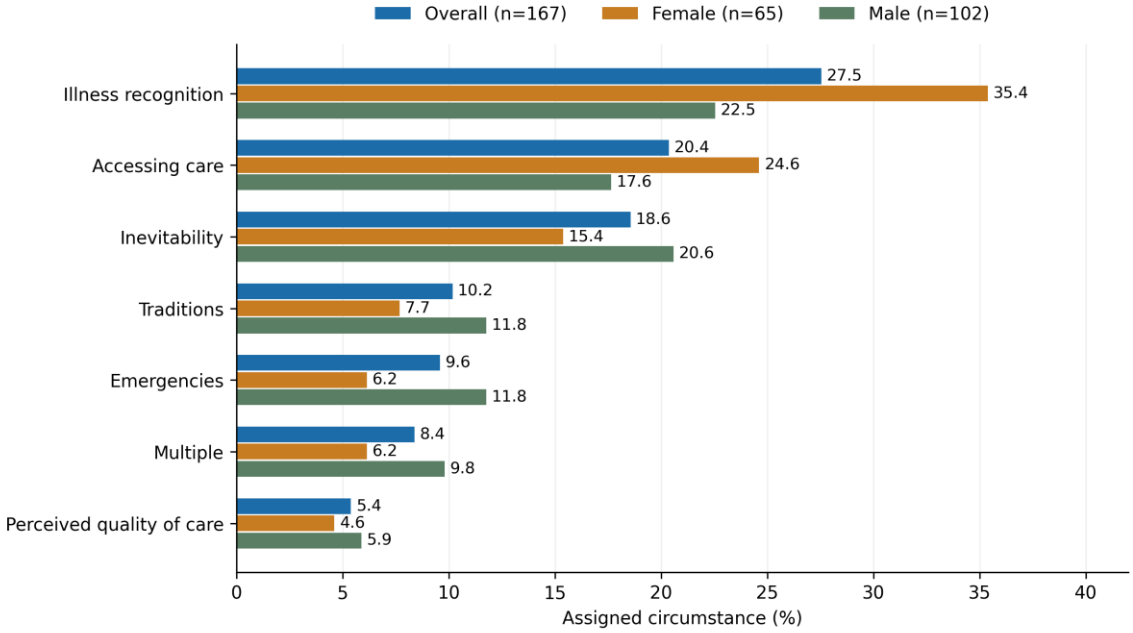


Figure S3. Circumstances surrounding the 167 linked eligible live-born deaths with InterVA-5 outputs, overall and by survey sex.

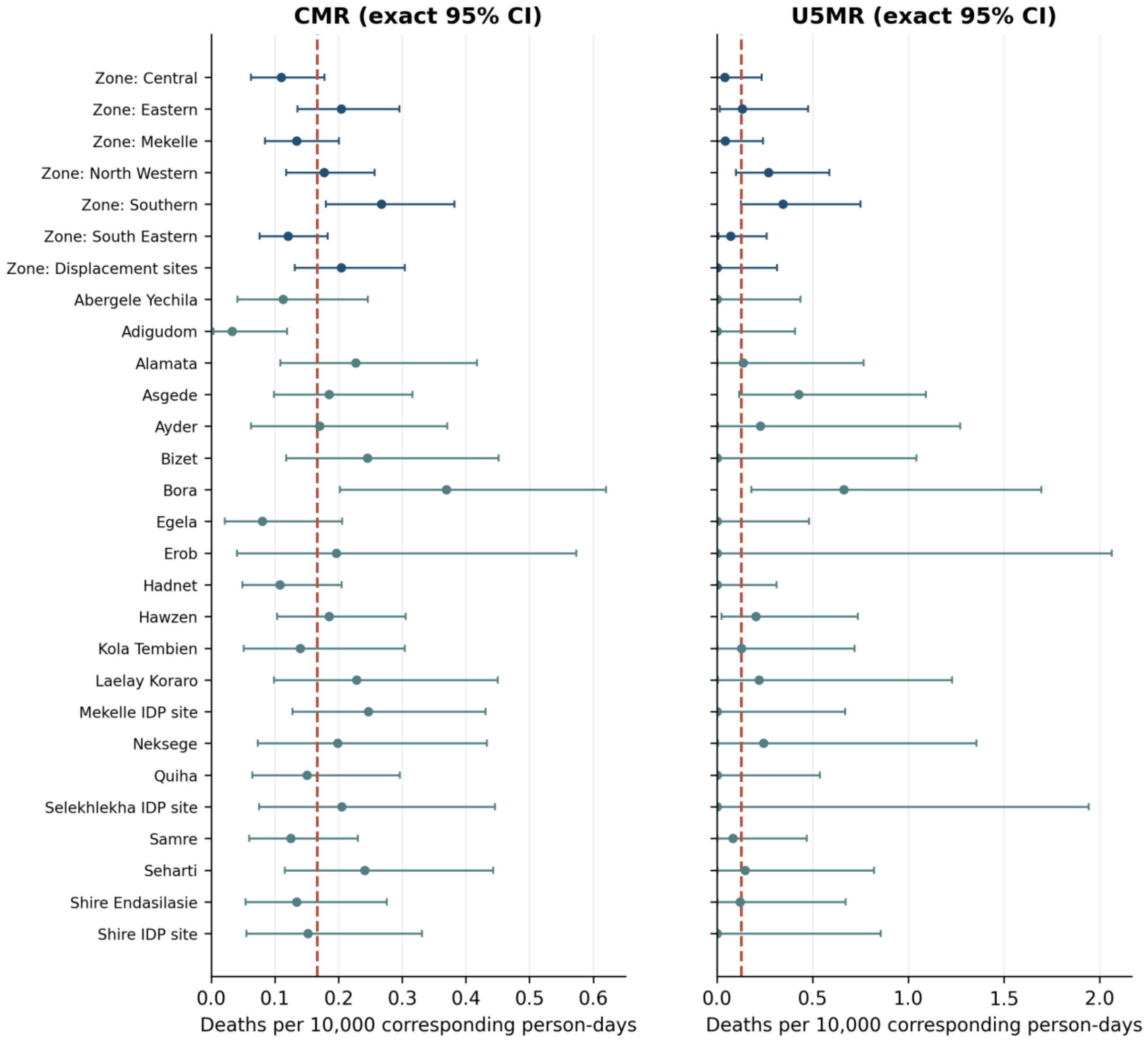


Figure S4. Geographical mortality rates and exact Poisson 95% CIs using the corrected 10,233,813-person-day exposure specification. Sparse counts and reconstructed exposures limit interpretation. Dashed lines indicate overall rates.

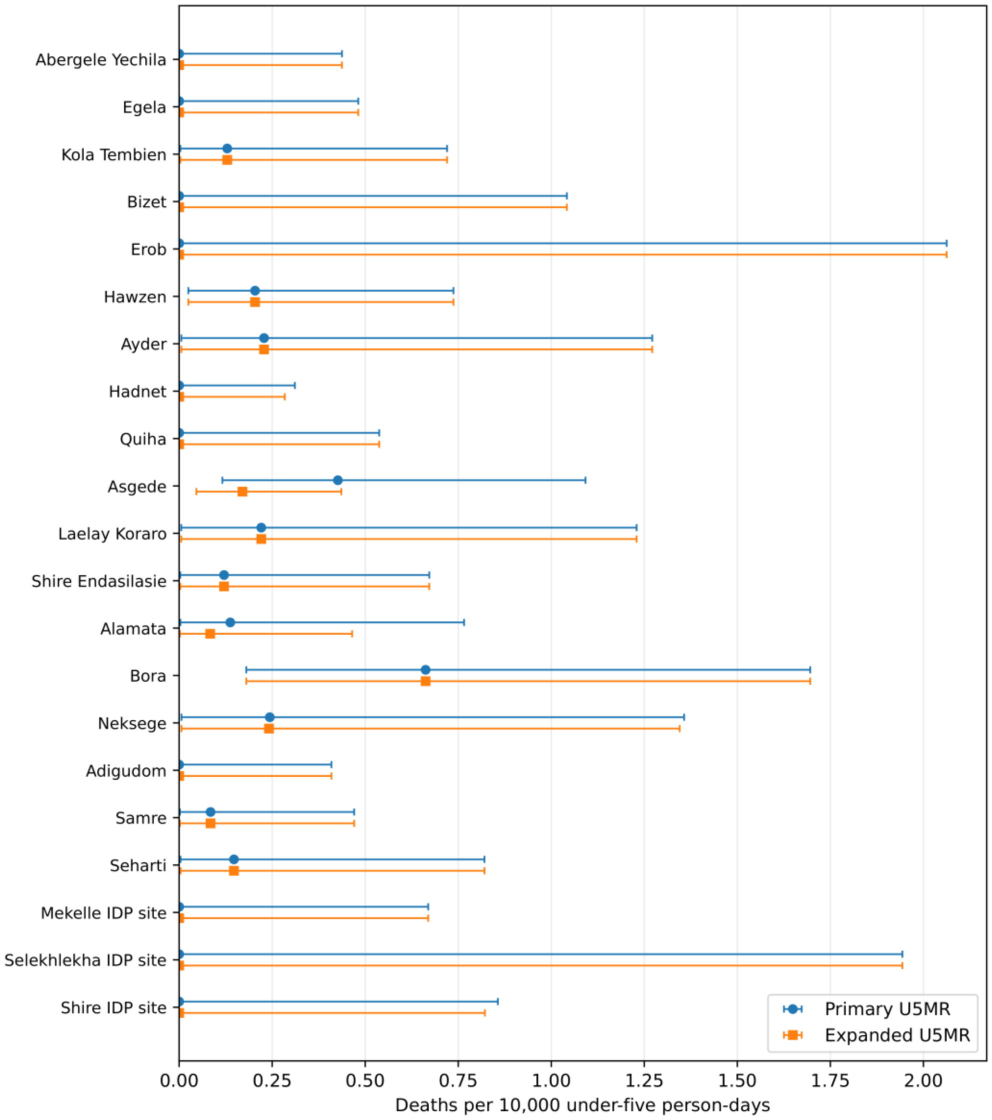


Figure S5. District-level humanitarian U5MR sensitivity to alternative age classifications.

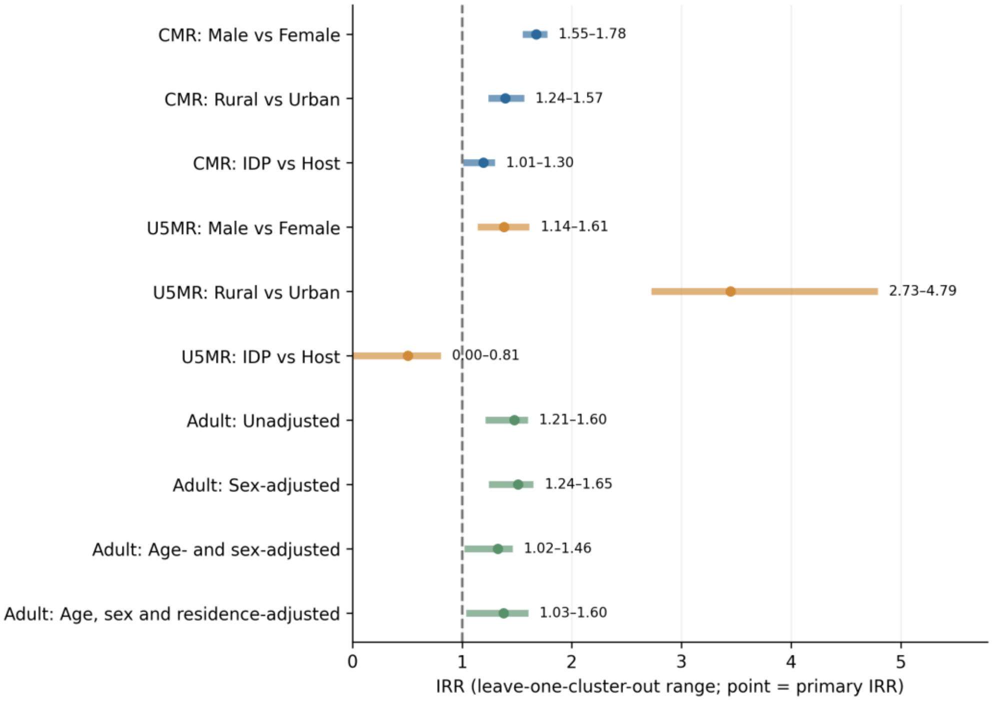


Figure S6. Leave-one-cluster-out sensitivity analysis of demographic and displacement-related mortality inequalities.
